# Longitudinal and spatial microbiome profiling reveals patient-specific bacterial and metabolite signatures in response to therapy across IBD cohorts

**DOI:** 10.64898/2026.12.22.26371284

**Authors:** Amira Metwaly, Mohamed Ahmed, Nassim Hammoudi, Heba Desoki, Chen Meng, Eva Rath, Lionel Le-Bouhris, Nikolai Koehler, Karin Kleigrewe, Matthieu Allez, Dirk Haller

## Abstract

**Background & Aims:** Biologic therapies are widely used to treat inflammatory bowel disease (IBD), but their effects on gut microbial composition and metabolism remain incompletely understood. We investigated longitudinal changes in fecal and mucosa-associated microbiota during biologic therapy, examined disease-associated fecal metabolomic profiles, and assessed the reproducibility of microbial signatures across cohorts

**Methods:** A prospective cohort of 41 CD patients and 35 UC patients was followed over 12 months of biologic therapy. Fecal and mucosal microbiota were profiled by 16S rRNA gene sequencing, and untargeted fecal metabolomics was performed by LC–MS. Multi-omics integration was conducted using MOFA and DIABLO. Findings were contextualized using two additional independent IBD cohorts and a large population-based healthy reference cohort, all processed through a harmonized bioinformatic pipeline (combined n = 1,377 stool samples).

**Results:** Approximately 69% of patients achieved clinical remission 1 year after initiation of biologic therapy. Microbial communities showed substantial inter-individual variability, with greater similarity between samples collected from the same patients, while disease phenotype and localization remained associated with distinct microbial patterns. Fecal microbial diversity was lower in CD than in UC, with significant enrichment of *Escherichia* in CD and a tendency toward higher relative abundances of *Faecalibacterium* and *Bifidobacterium* in UC. Ileal CD showed the lowest microbial diversity and the most distinct taxonomic profiles, while colonic CD more closely resembled UC. Longitudinal mucosal analysis revealed stable alpha diversity but modest compositional shifts over time, with heterogeneous and patient-specific trajectories. Taxonomy-based oxygen-tolerance classification indicated an increasing relative abundance of obligate anaerobes during follow-up in CD; however, this shift was not significantly associated with concurrent mucosal inflammation. Metabolomic profiling identified phenotype-associated differences and activity-associated alterations in UC, including enrichment of inflammatory lipid metabolites in active disease. Supervised multi-omics integration identified metabolome-driven discrimination between CD and UC that was supported by permutation testing. Cross-cohort comparison identified a concordant signature comprising 22 genus-level taxonomic features, predominantly characterized by depletion of short-chain fatty acid-associated Clostridiales across IBD cohorts.

**Conclusions:** Patient-specific mucosal microbiota profiles persisted during biologic therapy despite modest compositional changes. Fecal metabolomic profiles differed according to disease phenotype and UC activity, while cross-cohort analyses identified consistent IBD-associated taxonomic differences.

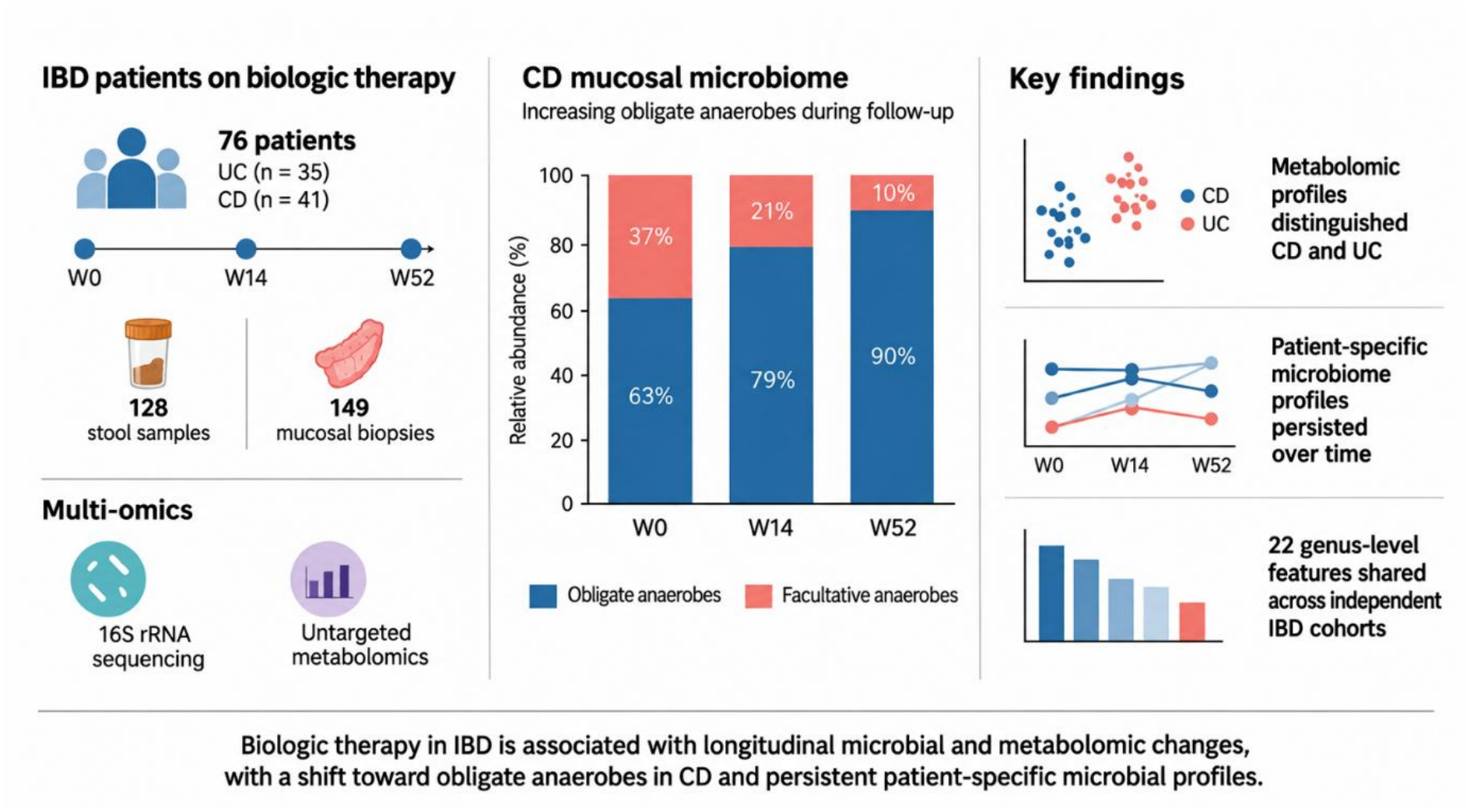

During biologic therapy, mucosal microbial diversity remained relatively stable despite compositional changes. Fecal metabolomic profiles provided complementary information on disease phenotype and activity, while cross-cohort comparisons identified reproducible IBD-associated taxa.

## Introduction

Inflammatory bowel disease (IBD), comprising Crohn’s disease (CD) and ulcerative colitis (UC), is characterized by chronic, relapsing intestinal inflammation involving complex interactions between host immunity, environmental factors, and the gut microbiota. IBD-associated dysbiosis commonly includes reduced microbial diversity, lower abundance of commensals such as *Faecalibacterium prausnitzii*, and enrichment of potentially pathogenic taxa, including *Escherichia coli* and *Klebsiella spp*^1,2^. Clinical evidence supporting the microbiome’s role in IBD pathogenesis includes fecal stream diversion studies showing disease remission during diversion and recurrence upon restoration ^3^ and the observation that most IBD animal models remain disease-free under germ-free conditions ^4^. Beyond compositional changes, IBD is also associated with changes in microbial metabolism, including altered bile acid and short-chain fatty acid (SCFA) profiles in comparison to healthy controls ^1,5,6^.

Biologic therapies, including anti-TNF and anti-integrin antibodies, are widely used to treat IBD, although a substantial proportion of patients do not respond ^7^, and it remains unclear how different biologics reshape the gut microbiome and its metabolic outputs. Previous studies have reported heterogeneous microbial responses to biologic therapy, but comparisons are limited by small sample sizes, differences in patient populations, and incomplete functional profiling. Differences in baseline microbiota composition between responders and non-responders have been reported, although methodological heterogeneity limits the reproducibility and clinical application of these signatures^8–10^. Therefore, longitudinal relationships between microbial composition, metabolic profiles, and treatment outcomes remain poorly understood. To address this, we established a prospective biotherapy cohort with repeated sampling, enabling the investigation of how microbial community composition, ecological features such as oxygen tolerance, and metabolic activity change in relation to therapy response.

Experimental studies suggest that inflammation-associated changes in the intestinal respiratory environment contribute to microbial dysbiosis by favouring facultative over obligate anaerobes. ^11,12^. Bäumler and colleagues have demonstrated that altered epithelial metabolism can increase intestinal oxygen availability, while inflammation-derived reactive oxygen and nitrogen species generate alternative respiratory electron acceptors, including tetrathionate and nitrate, that promote the expansion of facultative anaerobes such as *Enterobacteriaceae* ^13–15^. However, whether corresponding changes in microbial oxygen-tolerance composition occur during biologic therapy in patients with IBD remains poorly understood. We therefore assessed longitudinal changes in the relative abundance of bacterial genera classified by oxygen tolerance and examined their association with concurrent mucosal inflammation.

A major challenge in interpreting microbiome alterations in IBD lies in distinguishing causal from consequential changes, accounting for functional redundancy, and dealing with high interpersonal variability during individual disease courses. Integrating microbial and metabolite profiles may help characterize disease-associated differences that are not apparent from taxonomic data alone^10^. Moreover, methodological heterogeneity, including differences in sequencing regions, DNA extraction protocols, and bioinformatic pipelines can substantially bias microbial profiles ^16,17^. Additionally, much of the inter-individual variability in gut microbiota composition remains unexplained, even after accounting for known host, lifestyle, and environmental factors^18^. Treatments such as antibiotics and biologics can alter gut microbial composition^19^, introducing further variability between patients and underscoring the need to account for treatment history when identifying disease-associated microbial signatures. To test whether disease-associated microbial signatures are reproducible across populations, we complemented our biotherapy cohort with data from independent IBD patient cohorts and a large population-based healthy reference cohort. All datasets were processed using a common bioinformatic pipeline to improve comparability across cohorts.

In the present study, we investigated longitudinal changes in fecal and mucosa-associated microbiota in patients with CD and UC receiving biologic therapy, with particular attention to disease localization, activity and inferred oxygen tolerance. We integrated fecal microbial and metabolomic profiles to examine disease-associated differences and subsequently assessed the reproducibility of taxonomic alterations across independent IBD cohorts.

## Methods

### Study cohorts and patient recruitment: Study cohorts and patient recruitment

A total of 82 patients were enrolled, including 41 with CD, 35 with UC, and six with pouchitis. The present microbiome and metabolome analyses included the 76 CD and UC patients. Patients with pouchitis were followed clinically but excluded from the CD/UC molecular analyses. Patients were recruited between February 2016 and March 2018 at Hôpital Saint-Louis, Paris, France (Prof. Dr. Matthieu Allez), as part of a prospective, single-center observational cohort study (ELYP cohort), registered at ClinicalTrials.gov (NCT02693340). The study was approved by the French Ethics Committee at Hôpital Saint-Louis (approval reference: CPP 2016-01-05 RBM). All participants provided written informed consent prior to study procedures. Eligible patients were ≥18 years of age with active disease at baseline (W0), diagnosed according to ECCO criteria. Exclusion criteria included pregnancy or lactation. At enrollment, patients initiated biologic therapy, including anti-TNF agents (infliximab, adalimumab, or golimumab) or a newly approved biologic therapy (ustekinumab or vedolizumab) as part of routine clinical management. Patients were followed longitudinally for 12 months with scheduled visits at baseline (W0), week 14 (W14), and week 52 (W52). Stool and mucosal biopsy samples were collected at each visit, and blood samples were additionally obtained at W0, W6, W14, W30, and W52. Clinical assessments and microbiome sampling were performed at the scheduled study visits.

#### Clinical assessment

Disease activity was evaluated using validated indices. UC severity was measured using the Mayo score ^20^ and the Ulcerative Colitis Endoscopic Index of Severity (UCEIS)^21^. CD patients were assessed using the Harvey–Bradshaw Index (HBI) ^22^ and the Crohn’s Disease Endoscopic Index of Severity (CDEIS)^23^. Clinical response in CD was defined as a ≥4-point decrease in HBI compared with baseline and an overall HBI <8. For UC, clinical response was defined as a Mayo score ≤2, absence of rectal bleeding, and no subscore >1. Plasma C-reactive protein (CRP) levels were measured as a biomarker of inflammation ^24^ Baseline characteristics of enrolled patients are provided in **Table 1**.

**Table 1.**
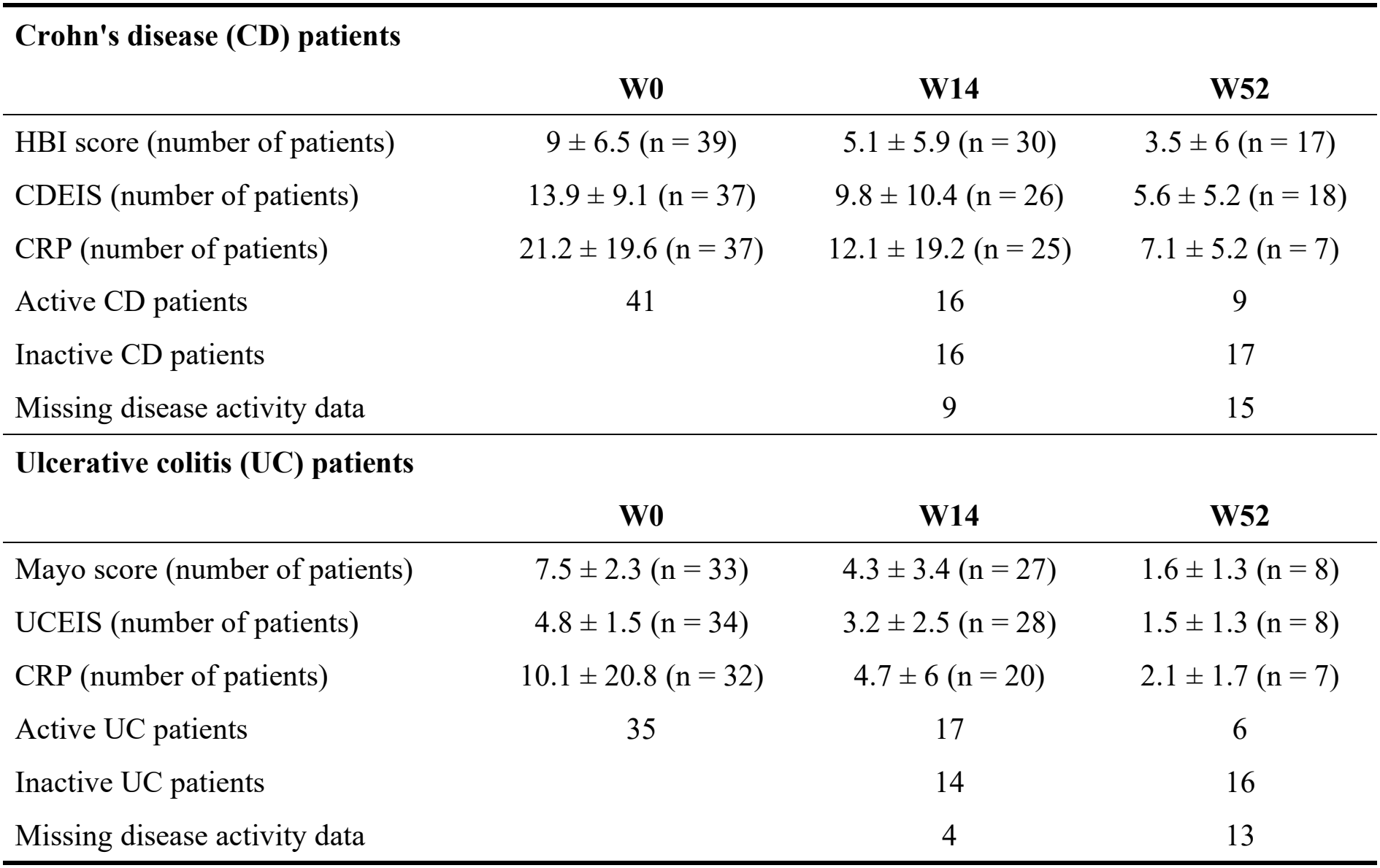
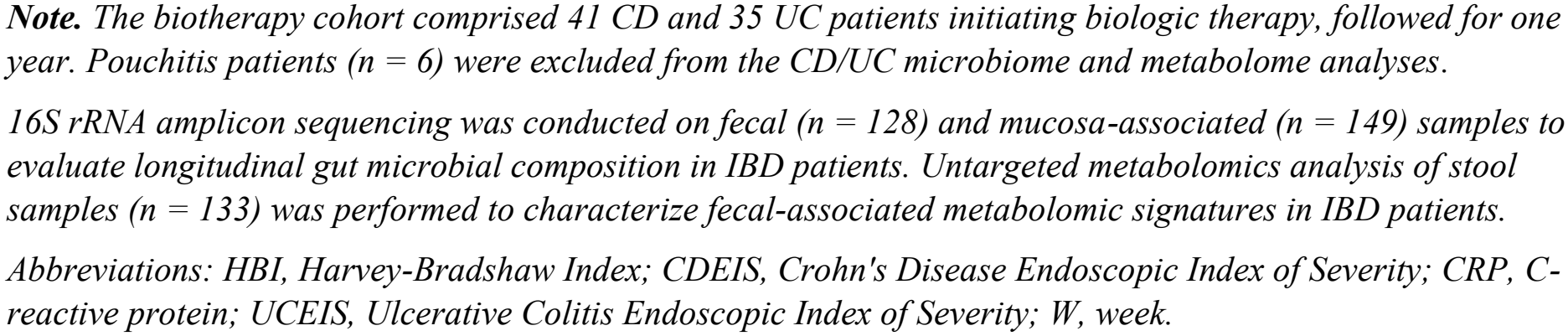
Phenotypic characterization of the biotherapy cohort.

#### Sample collection and storage

Stool samples were collected at home or in the clinic within 24 hours prior to each visit. At home, patients were instructed to store samples in their household freezer before transporting them to the study site in cooling bags. Upon arrival, aliquots were stored at –80°C. Mucosal biopsies were obtained during endoscopy from inflamed and non-inflamed regions of the ileum or colon, depending on disease location. Samples were immediately frozen at –80°C for subsequent DNA extraction.

#### DNA extraction from stool and biopsies

Metagenomic DNA was extracted from stool using a bead-beating and chemical lysis protocol based on the STAR procedure published before ^25^. In brief, fecal aliquots were combined with 0.1 mm silica beads and DNA stabilizing solution, followed by lysis buffer (5% N-lauroyl sarcosine, phosphate buffer, guanidine thiocyanate). Samples were incubated at 70°C for 1 h and subjected to mechanical lysis with a FastPrep-24 bead beater (3 × 40 s at 6.5 m/s). Polyvinylpolypyrrolidone (PVPP) was added to adsorb polyphenols. After centrifugation, supernatants were treated with RNase, and DNA was purified using NucleoSpin columns (Macherey-Nagel). DNA concentration and spectrophotometric purity were assessed using a NanoDrop spectrophotometer. Biopsy DNA was extracted using the NucleoSpin Tissue kit (Macherey-Nagel). Tissue samples were lysed in buffer containing EDTA, Triton X-100, and Tris/HCl (pH 8) supplemented with lysozyme. After incubation, proteinase K was added and samples were incubated at 56°C until complete lysis, followed by purification according to the manufacturer’s protocol.

#### 16S rRNA gene amplicon sequencing and microbiome profiling

The V3–V4 region of the 16S rRNA gene was amplified with primers 341F and 785R ^26^. To minimize amplification bias, a two-step PCR strategy was applied. Amplicons were quantified fluorometrically, normalized to 2 nM, purified using AMPure XP beads, and pooled for sequencing. Libraries were sequenced on an Illumina MiSeq platform (2 × 250 bp) with 25% PhiX spike-in. Positive (ZymoBIOMICS mock community) and negative controls (no-template and DNA stabilizer controls) were included in each run. Raw reads were processed with the IMNGS pipeline ^27^, using UPARSE ^28^ and UNOISE2 for OTU and zOTU generation, respectively. Sequences were quality filtered, trimmed, paired, and checked for chimeras with UCHIME ^29^. OTUs were clustered at 97% similarity, zOTUs at 100%. Features with <0.25% relative abundance across all samples were excluded. Taxonomic classification was performed using the RDP classifier^30^ and the SILVA database ^31^, with selected sequences validated against EzBioCloud^32^. Downstream analysis was conducted in R using the Rhea pipeline^33^. Alpha diversity was estimated using richness and Shannon effective indices; beta diversity was computed using generalized UniFrac distances and visualized with multidimensional scaling (MDS) and dendrograms^34^. Statistical testing of beta diversity was performed with PERMANOVA (adonis, vegan package). Differentially abundant genera between disease phenotype and localization groups were identified using MaAsLin2 ^35^, applying a linear mixed-effects model with patient identity included as a random effect to account for repeated longitudinal sampling within patients. Model coefficients were computed on log-transformed, total-sum-scaling (TSS)-normalized relative abundances; taxa were considered significant at a strict threshold of q < 0.05, with q < 0.25 reported as a trend-level, exploratory threshold, following Benjamini-Hochberg FDR correction. Random Forest classifiers were used to assess the discriminative signal of genus-level microbial profiles between disease phenotype (CD vs. UC) and disease localization pairs (iCD vs. UC, iCD vs. cCD, cCD vs. UC). Models were trained on baseline, single-timepoint-per-patient genus-level relative abundance profiles to avoid pseudo-replication from repeated sampling. Classifier performance was summarized as the area under the receiver operating characteristic curve (AUC).

#### Untargeted metabolomics and metabolomics data processing

Untargeted fecal metabolomics was performed at the Bavarian Center for Biomolecular Mass Spectrometry (BayBioMS, TUM). Stool samples were processed in Precellys lysis tubes, separated using HILIC (Waters BEH Amide) and reversed-phase (Phenomenex XB-C18) UHPLC columns, and analyzed on a TripleTOF 6600 Q-TOF MS (AB Sciex) in positive and negative ionization modes. Quality control (QC) samples pooled from all study samples were injected every tenth run. Samples were measured in randomized order using Information-Dependent Acquisition (IDA) mode. Instrument parameters included: curtain gas 35, temperature 500°C, ion spray voltage ±4500–5500 V, and mass range 50–2000 m/z. Raw data were converted to mzXML with ProteoWizard and processed in R using the xcms package ^36^. Peaks were identified using the matchedFilter algorithm, corrected for retention time drift, and grouped into features based on m/z and retention time. Features were annotated against an in-house metabolite library (123 compounds) and public databases including HMDB4.0 ^37^ and MSDIAL^38^. PCA was applied to visualize global patterns, and differential metabolite abundance was tested using Student’s t-test with Benjamini–Hochberg FDR correction.

#### Multi-omics data integration

Microbiome and metabolome data were integrated in collaboration with the LipiTUM group (TUM). Metabolite data were log-transformed and scaled to zero mean/unit variance; microbiome counts were centered log-ratio transformed with pseudo-count adjustment. Multi-Omics Factor Analysis (MOFA2) ^39^ was applied to identify latent factors driving shared variance. Supervised multi-omics integration was performed using DIABLO^40^ within the mixOmics^41^ package to assess discrimination between CD and UC and to investigate whether baseline microbial and metabolomic profiles could predict disease activity at W52.

#### Oxygen Tolerance Stratification

Bacterial genera were assigned to obligate or facultative anaerobe categories based on published aerotolerance annotations^42,43^ and the BacDive database^44^. Annotations from the three sources were merged by genus name, and genera absent from all three sources were annotated by literature review. Strictly aerobic and unclassified genera were excluded from the oxygen-tolerance analysis, resulting in a reference dataset of 1,433 genera classified as obligate or facultative anaerobes. Genus-level taxonomic assignments from the Rhea abundance table were matched to the aerotolerance reference, and relative abundances were summed per sample within each oxygen-tolerance category. This classification reflects the reported oxygen tolerance of bacterial genera rather than directly measuring intestinal oxygen availability, inflammation-associated reactive oxygen or nitrogen species, or the utilization of alternative respiratory electron acceptors such as nitrate and tetrathionate. Obligate-versus-facultative anaerobe abundance was compared cross-sectionally between CD and UC patients. Longitudinal analyses were restricted to CD patients with mucosal samples available at all three visits (W0, W14, and W52).

#### Cross-cohort microbiome processing and comparative analysis

To assess the reproducibility of IBD-associated microbial alterations, we compared three independent IBD cohorts: UC (n = 260), CD patients undergoing hematopoietic stem cell transplantation (HSCT, n = 153), and the longitudinal biotherapy cohort (n = 147), with a population-based healthy reference cohort (n = 817). Although the cohorts originated from different clinical and geographical settings, all samples underwent DNA extraction, 16S rRNA gene amplification, library preparation, and sequencing at the Core Facility Microbiome (TUM), following standardized laboratory protocols. All raw sequencing data were subsequently processed through the same computational bioinformatics pipeline, including quality filtering, sequence processing, taxonomic classification, and downstream microbiome analysis. This centralized and standardized workflow ensured consistency in wet-laboratory and computational procedures across all four cohorts, substantially reducing technical variability associated with differences in DNA extraction, sequencing platforms, and bioinformatic processing. Each IBD cohort was compared against the shared healthy reference, and genus-level taxonomic features were retained if they showed significant differential abundance (FDR < 0.05) in all three comparisons, with a consistent direction of change.

## Results

### Characterization and clinical outcomes of the biotherapy cohort

The biotherapy cohort included 82 patients with inflammatory bowel disease (IBD), comprising 41 Crohn’s disease (CD) and 35 ulcerative colitis (UC) patients; an additional 6 pouchitis patients were enrolled and followed clinically but were excluded from the molecular analyses presented here. All patients initiated biologic therapy and were scheduled for follow-up over 52 weeks. At baseline (W0), all participants presented with active disease, confirmed by clinical indices and endoscopic evaluation. Disease activity was classified using the study-specific HBI and Mayo criteria. Changes in CRP and endoscopic disease activity indices were examined as additional measures of clinical status. Clinical remission, defined by reductions in CRP, HBI, and Mayo scores, and by endoscopic indices (CDEIS for CD and UCEIS for UC) was achieved in approximately 69% of CD and UC patients during follow-up **(Table 1).** In CD patients, HBI scores decreased from 9 ± 6.5 at baseline (n = 39) to 3.5 ± 6 at week 52 (n = 17), paralleled by reductions in CDEIS (13.9 ± 9.1 to 5.6 ± 5.2) and CRP (21.2 ± 19.6 to 7.1 ± 5.2). In UC, Mayo scores declined from 7.5 ± 2.3 at baseline (n = 33) to 1.6 ± 1.3 at week 52 (n = 8), and UCEIS from 4.8 ± 1.5 to 1.5 ± 1.3, with CRP falling from 10.1 ± 20.8 to 2.1 ± 1.7. Pouchitis patients showed comparable clinical improvement over the same period (mean CRP declining from 16.5 ± 16.5 at baseline [n = 6] to 2.7 ± 3.1 at week 52 [n = 3]) but, given the small sample size and distinct disease biology, were not included in the microbial or metabolomic analyses below. Clinical activity indices decreased during follow-up, consistent with improvement in disease activity. We next examined fecal and mucosa-associated microbiota profiles across the three study visits. We performed 16S rRNA gene sequencing on 128 stool samples and 149 mucosal biopsy samples collected from CD and UC patients at W0, W14, and W52. In parallel, untargeted metabolomics was performed on 133 stool samples from the same two disease groups to characterize fecal metabolite differences associated with disease phenotype and activity. Matched stool microbiome and metabolome data were integrated to examine disease-associated microbial and metabolic features.

### Mucosal and fecal microbiota exhibit consistent disease-associated patterns, with distinct profiles in ileal CD

We analyzed 149 mucosal biopsy samples from 69 patients (37 CD and 32 UC). Of these, 139 samples were included in localization-specific comparisons. The localization-specific analysis included 70 UC, 21 ileal CD (iCD), and 48 colonic CD (cCD) samples; the remaining ten samples were excluded because of ambiguous localization or distinct surgical anatomy.

Alpha-diversity analysis revealed a consistent gradient: richness and Shannon effective diversity were lowest in ileal CD, intermediate in colonic CD, and highest in UC (all pairwise comparisons p < 0.05) (**Figure 1B–C**). These findings indicate that ileal CD showed the greatest reduction in mucosal microbial diversity, while colonic CD mucosa shares greater similarity with UC. Beta-diversity analysis also showed greater separation of ileal CD, whereas colonic CD and UC profiles overlapped substantially (PERMANOVA R² = 5.5%, p = 0.001; **Figure 1A**). MaAsLin2 identified genera differentiating each localization pair **(Figure 1D–F).** Relative to UC, *Escherichia* was more abundant in ileal CD, while ileal CD showed lower relative abundances of several commensal genera, including *Faecalibacterium*, *Lachnospira*, *Coprococcus*, *Bifidobacterium,* and *Gemmiger* (all *q* < 0.05; 18 of 31 significant genera reached this strict threshold; **Figure 1D**). Direct comparison of iCD and cCD showed higher abundances of several disease-associated genera, including *Escherichia*, *Acidaminococcus,* and *Veillonella*, while cCD retained higher levels of commensal genera, including several previously associated with SCFA production, including *Faecalibacterium, Bifidobacterium, Gemmiger, Holdemanella, Fusicatenibacter, Dorea*, and *Clostridium cluster XIVb* **(Figure 1E)**. By contrast, cCD and UC differed at markedly fewer genera, consistent with their compositional overlap on ordination **(Figure 1F).** A random forest classifier applied to the same three pairwise comparisons showed that classification performance varied between localization groups, with the highest AUC for ileal CD versus UC (0.861) and the lowest for ileal versus colonic CD (0.586) **(Figure 1G).** Family-level composition across the three groups is shown **(Figure 1H).** Overall, mucosal microbial profiles differed by disease localization. Ileal CD showed lower diversity and more distinct taxonomic composition, whereas colonic CD overlapped more closely with UC.

**Figure 1.**
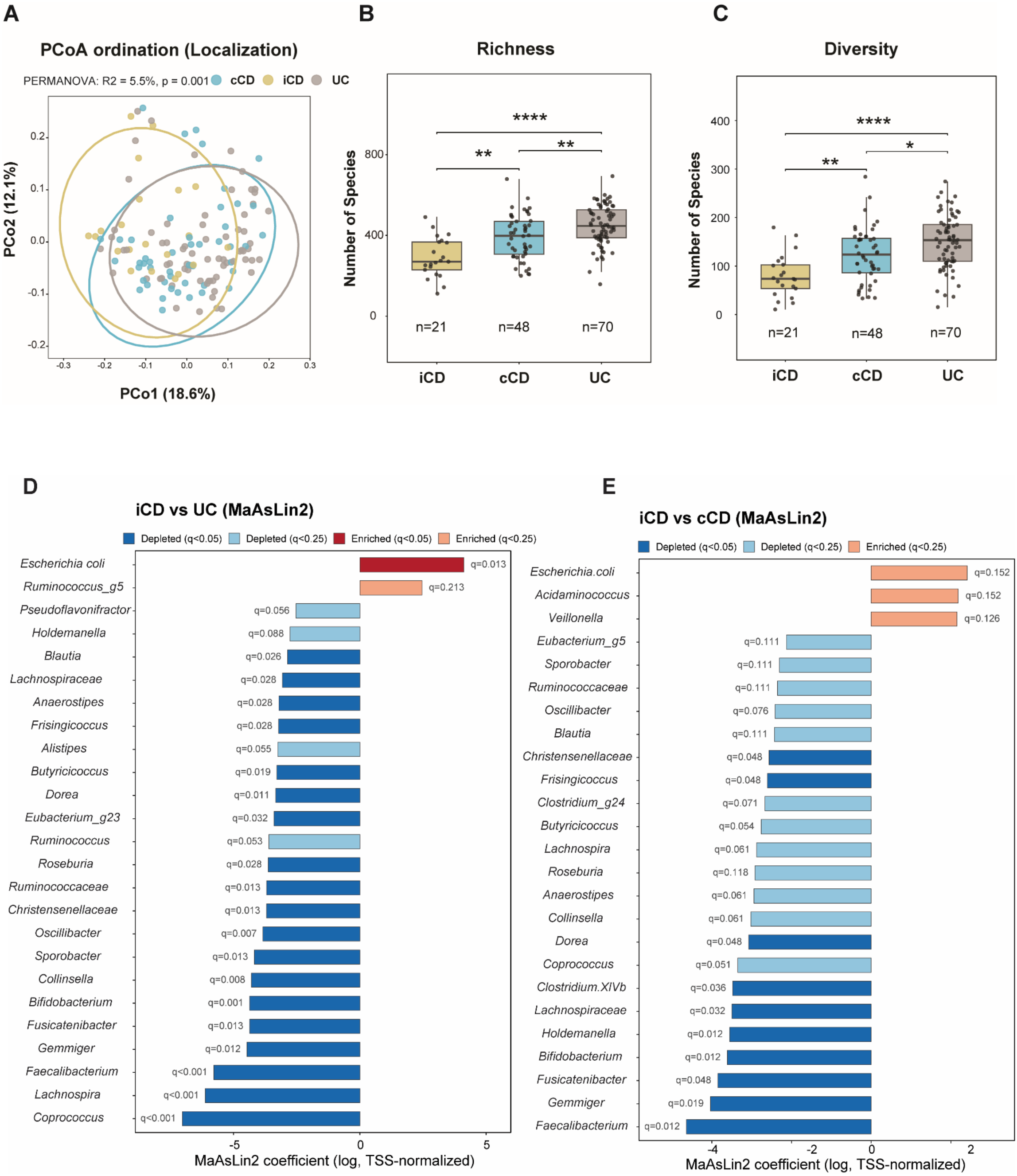
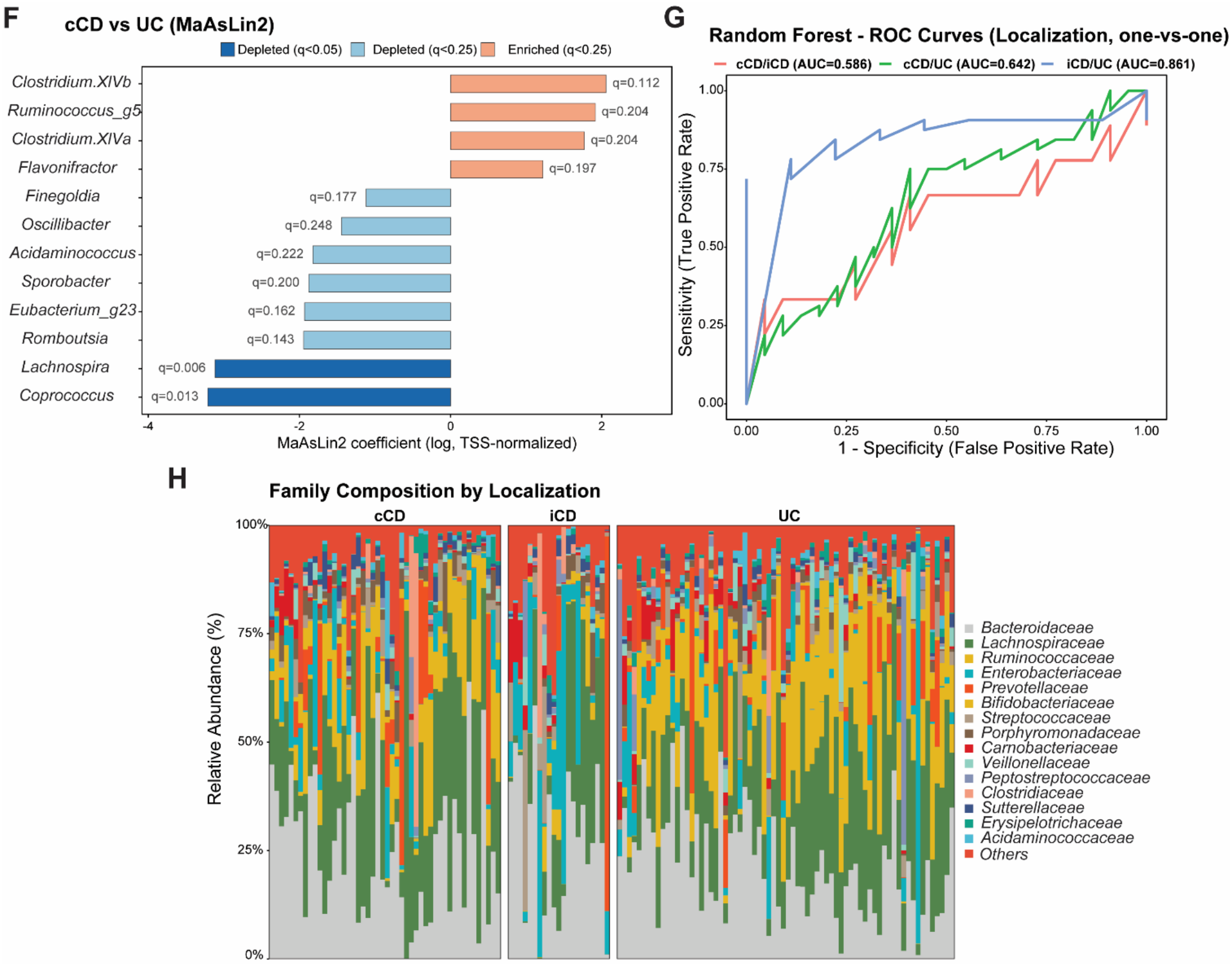
Mucosa-associated microbiota profiles in the biotherapy cohort differ by disease localization. **(A)** Principal coordinates analysis (PCoA) based on generalized UniFrac distances of mucosal microbiota profiles, showing distinct clustering of iCD samples, while cCD overlapped more closely with UC (PERMANOVA R² = 5.5%, p = 0.001). **(B–C)** Alpha diversity showing bacterial richness **(B)** and Shannon effective diversity **(C)** in 21 ileal CD, 48 colonic CD, and 70 UC mucosal samples **(D–F)** MaAsLin2 differential-abundance results for each localization comparison, with coefficients and adjusted q-values indicating the direction and significance of associations **(G)** Random Forest classification (one-vs-one) of the three localization pairs. **(H)** Family-level relative abundance composition across the three localization groups.

### Patient-specific mucosal microbiota profiles persist during biologic therapy

Longitudinal analysis included 75 mucosal biopsies from 25 patients (10 CD and 15 UC) sampled at baseline (W0), week 14 (W14), and week 52 (W52). Richness and Shannon effective diversity remained largely unchanged over time (mixed-effects models, all p > 0.26; **Supplementary Figure S1A–B**). In contrast, community composition showed modest but significant temporal variation (generalized UniFrac PERMANOVA, p = 0.039), with a significant timepoint-by-group interaction (p = 0.023). Consistent with these temporal changes, Bray–Curtis distance from each patient’s baseline community tended to increase between W14 and W52 in CD, although this difference did not reach statistical significance (paired Wilcoxon, p = 0.084, n = 10). No corresponding change was detected in UC (p = 0.8, n = 15; **Supplementary Figure S1C**). Despite these changes, mucosal microbiota profiles remained more similar within individual patients than between patients (**Supplementary Figure S1D**), suggesting persistence of patient-specific microbial characteristics during biologic therapy. Trajectory classification further highlighted inter-individual variability, with 52% of patients (13/25) classified as stable, 24% (6/25) as partially stable, and 24% (6/25) as shifting (**Supplementary Figure S1E**). Patient-level clustering and associated taxonomic and clinical annotations are shown in **Supplementary Figure S1F**).

### Ecological dynamics of obligate and facultative anaerobes during biologic therapy

To investigate changes in mucosal microbial ecology during biologic therapy, bacterial genera were classified according to their reported oxygen tolerance. Across the mucosal samples, obligate anaerobes predominated in both CD and UC (84.0% and 89.8%, respectively; **Supplementary Figure S2A–B**). In the longitudinal CD subset (n = 10), the relative abundance of obligate anaerobes increased from 63% at baseline to 79% at W14 and 90% at W52, accompanied by a corresponding decrease in facultative anaerobes (37%, 21% and 10%, respectively; **Figure 2A**). Although individual trajectories varied (**Figure 2B; Supplementary Figure S2C**), the overall pattern suggested a shift toward obligate anaerobe predominance during follow-up. However, these changes were not significantly associated with concurrent mucosal inflammation status (**Figure 2B; Supplementary Figure S2D**). Thus, the observed ecological shifts could not be directly linked to changes in local mucosal inflammation.

**Figure 2.**
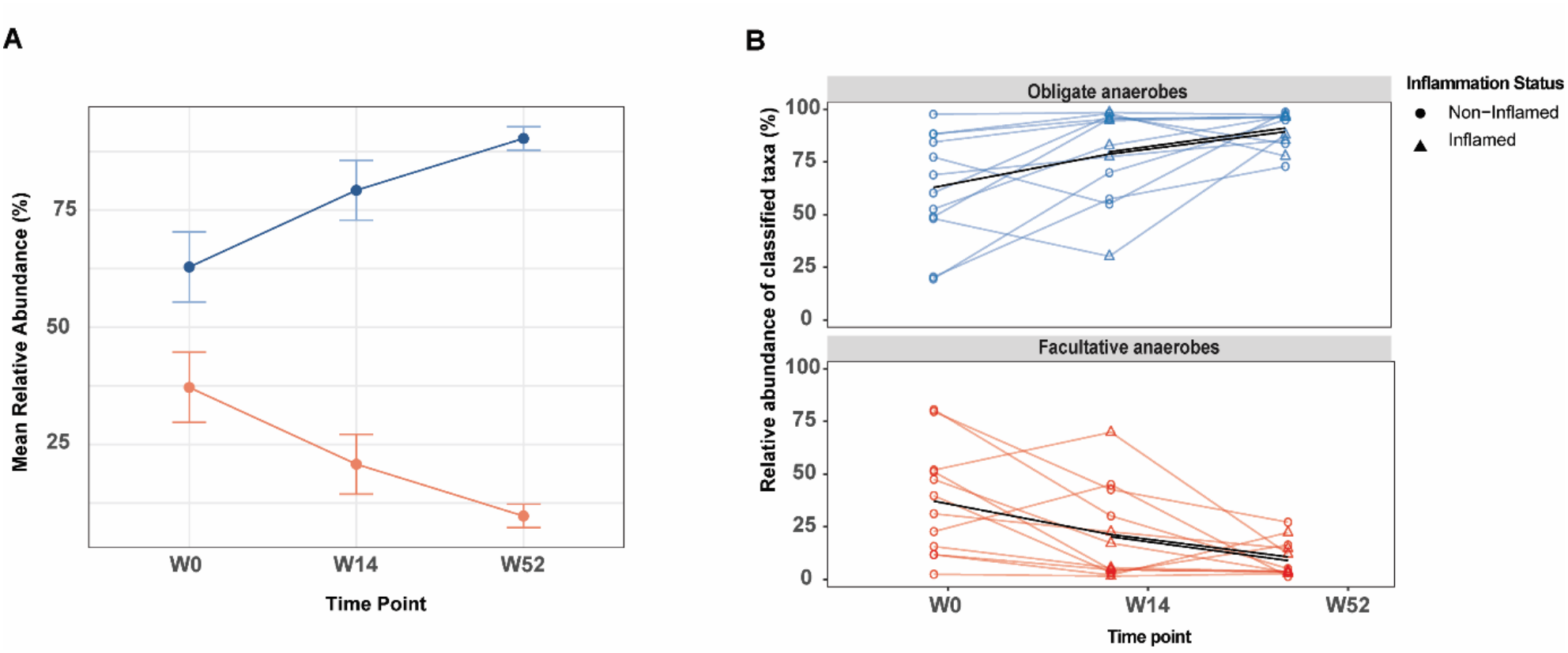
Longitudinal changes in inferred mucosal oxygen-tolerance composition during biologic therapy in Crohn’s disease. **(A)** Mean relative abundance of bacterial genera classified as obligate anaerobes (blue) or facultative anaerobes (orange) at baseline (W0), week 14 (W14), and week 52 (W52) in patients with Crohn’s disease (n = 10). **(B)** Individual patient trajectories of obligate (upper panel) and facultative (lower panel) anaerobe relative abundances across the three visits. Coloured lines represent individual patients, while black lines indicate group means. Symbols indicate concurrent mucosal inflammation status (circles, non-inflamed; triangles, inflamed). Oxygen tolerance was inferred from published genus-level annotations, and relative abundances were calculated among classified taxa.

### Fecal microbiota composition differs by disease phenotype and localization during biologic therapy

To assess the influence of disease phenotype and localization on microbial community structure, we analyzed 128 stool samples, including 64 from patients with CD and 64 from patients with UC. Among CD samples, 17 were classified as ileal CD and 41 as colonic CD; six samples with unresolved localization were excluded from localization-specific comparisons. Beta-diversity analysis based on generalized UniFrac distances demonstrated substantial inter-individual variability. Disease phenotype was significantly associated with microbiota composition but explained only 3.6% of the variation (PERMANOVA, p = 0.001) **(Figure 3A).** Stratification by disease localization revealed a stronger association with community composition (PERMANOVA R² = 6.6%, p = 0.001), with ileal CD showing greater separation from the overlapping colonic CD and UC profiles. Both CD and UC microbiota were dominated by the major phyla Firmicutes and Bacteroidota, with additional contributions from Proteobacteriota and Actinobacteriota (**Figure 3F**, family level). Stratification by disease activity did not reveal a statistically significant shift in community structure overall (Activity PERMANOVA R² = 0.7%, *p* = 0.562). The overall distribution of samples across the ordination is consistent with patient-specific signatures explaining a larger fraction of variance than disease phenotype or activity alone. Alpha-diversity comparisons showed significant reductions in observed richness in CD relative to UC (Wilcoxon test, *p* = 0.0004, BH-adjusted *p* = 0.0026; mean richness UC = 385.5, CD = 307.8) and a corresponding reduction in Shannon effective diversity (*p* = 0.003, BH-adjusted *p* = 0.006; mean UC = 127.5, CD = 95.5). However, stratifying alpha diversity by disease activity within each phenotype did not reveal a significant effect of activity on richness or Shannon diversity in either CD or UC (Wilcoxon ns for both comparisons in both subtypes; **Figure 3B, C**). This indicates that, in this cohort, loss of microbial diversity distinguishes CD from UC, but activity state within a phenotype was not independently associated with a further, statistically detectable reduction in diversity. Stratification by disease localization, by contrast, revealed clear differences: iCD patients exhibited the lowest richness (iCD vs. cCD, *p* < 0.01; cCD vs. UC, *p* < 0.05; iCD vs. UC, *p* < 0.0001) and lowest Shannon diversity (iCD vs. cCD, *p* < 0.05; iCD vs. UC, *p* < 0.001; cCD vs. UC, not significant), followed by cCD, while UC patients displayed the highest diversity (**Figure 3D, E**). These findings indicate that ileal involvement in CD is associated with greater ecological disruption than colonic CD, with UC showing comparatively preserved microbial diversity, MaAsLin2 (linear mixed-effects modeling with a patient-level random effect, applied to account for repeated longitudinal sampling within patients) identified genera differentially abundant between CD and UC **(Figure 3G).** At a strict threshold (*q* < 0.05), *Escherichia* was significantly enriched in CD (*q* = 0.046) and *Faecalicoccus* increased in UC (*q* = 0.006). An additional 13 taxonomic features showed a trend toward differential abundance at a more permissive threshold (q < 0.25), predominantly reflecting relative depletion in CD of commensal and butyrate-associated taxa, including *Faecalibacterium* (*q*= 0.077), *Bifidobacterium* (*q* = 0.077), *Lachnospiraceae* (*q* = 0.191), *Ruminococcus2* (*q* = 0.120), *Butyricicoccus* (*q* = 0.104), *Anaerostipes* (*q* = 0.106), *Collinsella* (*q* = 0.120), *Clostridium IV* (*q* = 0.077), *Lactobacillus* (*q* = 0.077), *Romboutsia* (*q* = 0.107), *Dorea* (*q* = 0.120), *Olsenella* (*q* = 0.106), and *Erysipelotrichaceae (q* = 0.097). These patterns show several commensal taxa, including genera previously associated with butyrate production, showed higher relative abundance in UC, although most differences were observed only at the exploratory thresholds. A Random Forest classifier trained on baseline (single time-point per patient) genus-level profiles discriminated CD from UC with an AUC of 0.714 **(Figure 3H).**

**Figure 3.**
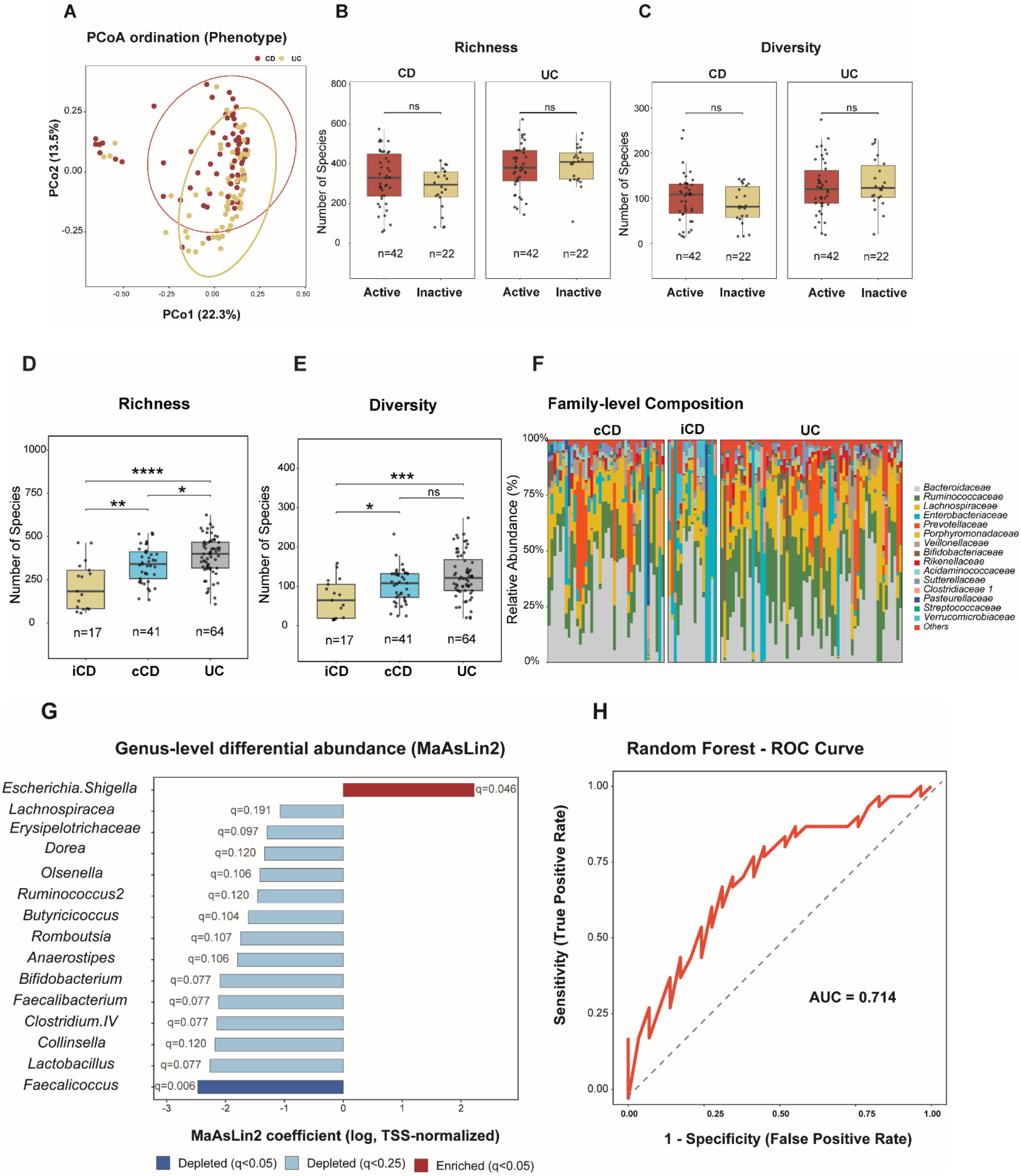
Fecal microbiota composition by disease phenotype, localization, and activity during biologic therapy. **(A)** Principal coordinates analysis (PCoA) of generalized UniFrac distances, colored by disease phenotype (CD, red; UC, gold), with 95% confidence ellipses. PERMANOVA R² and *p*-value are reported on the panel. **(B, C)** Alpha diversity: richness **(B)** and Shannon effective diversity **(C)**, compared between Active and Inactive disease states, faceted by phenotype (CD, UC). Boxplots show median, interquartile range, and individual samples (points); *n* per group indicated below each box; brackets show Wilcoxon rank-sum test significance (ns = not significant). **(D, E)** Alpha diversity: richness **(D)** and Shannon effective diversity **(E)**, compared across disease localization (iCD, cCD, UC). Pairwise Wilcoxon comparisons shown above each panel (*\*p* < 0.05, ** *p* < 0.01, *** *p*< 0.001, **** *p*< 0.0001, ns = not significant). **(F)** Family-level relative abundance composition, individual samples ordered by localization (cCD, iCD, UC); the 15 most abundant families are shown individually, remaining families grouped as “Others” **(G)** Genus-level differential abundance between CD and UC estimated by MaAsLin2 (linear mixed-effects model with patient as a random effect, to account for repeated longitudinal sampling). Bars show model coefficients (log, TSS-normalized abundance) for genera passing *q*< 0.25; bar color indicates enrichment direction and significance tier (*q* < 0.05 vs. *q* < 0.25); exact *q*-values are annotated at each bar. **(H)** Receiver operating characteristic (ROC) curve for a Random Forest classifier distinguishing CD from UC using baseline (single time-point per patient) genus-level relative abundance profiles; area under the curve (AUC) =0.714

Together, these results show that fecal microbial diversity and composition differed by disease phenotype and localization, with the strongest differences observed in ileal CD. Disease activity showed no significant association with alpha diversity within either phenotype. CD is characterized by reduced diversity and enrichment of *Escherichia*, whereas UC retains higher levels of beneficial commensals such as *Faecalicoccus, Faecalibacterium*, and *Bifidobacterium*. These findings showed broadly consistent disease-associated patterns with the mucosal analyses, although the datasets were analysed independently and the disease-group comparisons differed.

### Fecal metabolomic profiles differ by disease phenotype and UC activity

To examine fecal metabolite profiles in relation to disease phenotype and activity, we performed untargeted metabolomics on stool samples from patients with CD and UC. The analysis included 133 stool samples, comprising 67 CD and 66 UC samples. Samples were analyzed using HILIC and reversed-phase chromatography in positive and negative ionization modes. PCA showed limited separation by disease phenotype across the four modes, with the clearest separation observed in the HILIC analyses **(Supplementary Figure S3A).** Differential abundance analysis identified several metabolic features that differed significantly between CD and UC **(Figure 4A).** Among the 54 reported differential metabolomic features, 21 showed higher intensities in CD and 33 in UC. CD samples showed higher abundances of several fatty acid- and bile acid-related features, putatively annotated as hyodeoxycholic acid, lithocholenic acid, and eicosenoic acid. In contrast, UC samples showed higher abundances of features putatively annotated as acetaminophen, N-acetyl-5-aminosalicylic acid, and 1,7-dimethyluric acid **(Table S1).**

**Figure 4.**
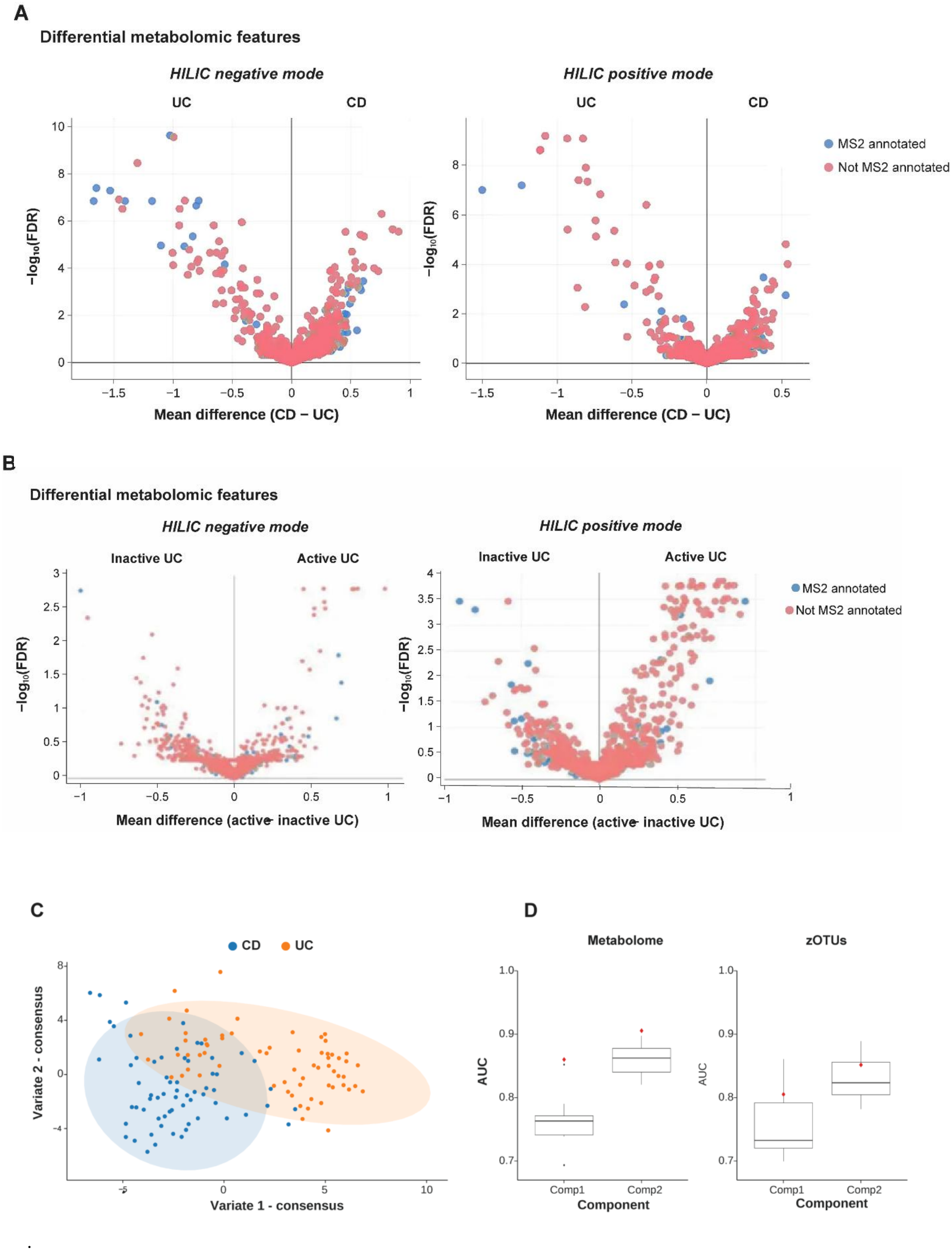
Fecal metabolomic signatures associated with IBD phenotype and disease activity and their contribution to multi-omics discrimination. **(A)** Volcano plots showing differential metabolite features between CD and UC in HILIC negative (left) and positive (right) ionization modes. The x-axis indicates mean abundance differences (CD − UC), and the y-axis shows −log10(FDR). **(B)** Volcano plots showing differential metabolite features between active and inactive UC in HILIC negative (left) and positive (right) modes. The x-axis indicates mean abundance differences (active − inactive), and the y-axis shows −log10(FDR). In (A–B), MS/MS-annotated features are highlighted in blue and non-annotated features in red. **(C)** Supervised DIABLO ordination integrating fecal microbiome and metabolome profiles, colored by disease phenotype (CD vs. UC). **(D)** Permutation-based evaluation of DIABLO discrimination between CD and UC. Observed AUC values (red diamonds) are compared with the distributions obtained by permutation testing (boxplots) for the metabolomic and microbial data layers. Significant discrimination was observed in the metabolomic layer (p < 0.01), but not in the microbial layer (p = 0.1–0.4).

Disease activity classification was available for 65 UC samples, of which 43 were classified as active and 22 as inactive. PCA showed partial separation between active and inactive UC samples, particularly along PC1 in the HILIC modes **(Supplementary Figure S3B).** Of the 20 reported differential metabolomic features, eight showed higher intensities in active UC and 12 in inactive UC. Active UC samples showed higher abundances of inflammation-associated lipid features, putatively annotated as platelet-activating factor and lactosylceramide, whereas inactive UC samples showed higher abundances of several bile acid-related features, with candidate annotations including lithocholenic acid, hyodeoxycholic acid, and chenodeoxycholic acid **(Figure 4B; Table S1)**. By contrast, the corresponding comparisons in CD did not identify statistically significant differences after multiple-testing correction.

To further investigate whether these metabolomic differences contributed to integrated microbial and metabolic signatures, we combined fecal microbiome and metabolome data using unsupervised Multi-Omics Factor Analysis (MOFA2) and supervised Data Integration Analysis for Biomarker discovery (DIABLO). MOFA2 did not reveal clear separation by disease phenotype (CD vs. UC) or activity status (active vs. inactive), suggesting that these variables did not account for the major variation captured by the model **(Supplementary Figure S3C).** DIABLO analysis of disease phenotype showed partial separation between CD and UC **(Figure 4C),** with higher observed discrimination than under randomization in the metabolomic layer (AUC ≈ 0.86–0.91; **Figure 4D).** The microbial layer did not reach significance (p = 0.1–0.4), suggesting that phenotype discrimination was primarily driven by metabolomic features. The DIABLO model selected 28 metabolomic features, of which 26 had putative MS1 annotations and 14 carried an MS2 annotation flag. These included features putatively annotated as mesalazine, N-acetyl-5-aminosalicylic acid, and acetaminophen. Interestingly, all seven selected microbial features were taxonomically assigned to *Escherichia/Shigella* **(Table S2A–B),** consistent with the differential abundance patterns observed in the fecal microbiota. We also applied DIABLO to assess whether baseline microbial and metabolic profiles could predict disease activity at W52. Although the model showed apparent separation between patients classified as active or inactive at W52 **(Supplementary Figure S3D**), none of the observed AUC values reached statistical significance in permutation testing (p = 0.3–0.8; **Supplementary Figure S3E**). The model selected 22 metabolomic features, including putative annotations for lithocholic acid and trehalose-6-phosphate, and seven microbial features assigned to the genera *Streptococcus*, *Acidaminococcus*, and *Fusicatenibacter* **(Table S3A–B).** Given the limited baseline sample size and the lack of significant predictive performance, these features were considered exploratory.

### A reproducible taxonomic signature of IBD-associated dysbiosis across independent cohorts

To examine the reproducibility of IBD-associated microbial differences, we compared three IBD cohorts with a population-based healthy reference cohort. The comparison included UC (n = 260), HSCT-treated CD (n = 153), and biotherapy (n = 147) cohorts, together with the healthy reference cohort (n = 817) ^45–47^ **(Figure 5).** Importantly, all four cohorts underwent DNA extraction, 16S rRNA gene sequencing, and subsequent bioinformatic processing at the same Core Facility Microbiome (TUM), using standardized laboratory and computational workflows. This centralized processing substantially reduced inter-cohort technical heterogeneity and enabled direct comparison of microbial profiles generated under consistent analytical conditions. Bray–Curtis ordination showed partial separation between IBD and healthy samples, with substantial overlap among cohorts **(Figure 5A, B)**, consistent with the inter-individual variability we observed throughout this study. Alpha diversity, however, showed a clear and consistent pattern: The HSCT and biotherapy cohorts showed the lowest Shannon diversity relative to the healthy reference and UC patients **(Figure 5C),** reflecting the more severe ecological disruption typically associated with advanced, refractory disease.

**Figure 5.**
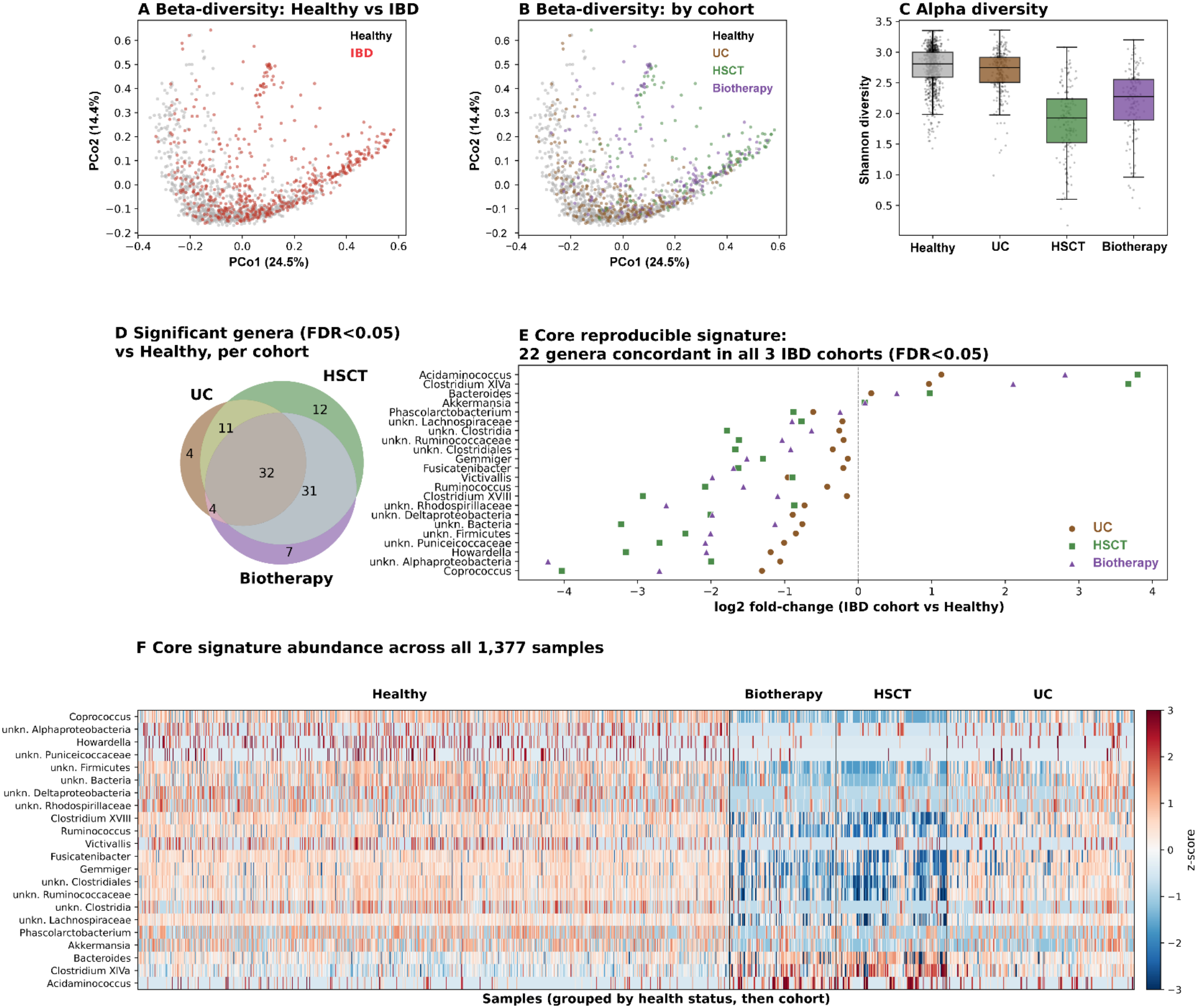
A conserved core signature of IBD-associated dysbiosis across three independent cohorts. Beta-diversity (Bray-Curtis PCoA) of 1,377 stool samples from a healthy population reference cohort (n = 817) and three independent IBD cohorts, including ulcerative colitis (UC, n = 260), Crohn’s disease patients undergoing hematopoietic stem cell transplantation (HSCT, n = 153), and the longitudinal biotherapy cohort (n = 147) all sequenced, and processed through the same bioinformatic pipeline. **(A)** Samples colored by health status show partial separation of IBD from healthy individuals, with substantial overlap reflecting high inter-individual variation. **(B)** The same ordination colored by cohort shows no distinct cohort-specific clustering. **(C)** Alpha diversity (Shannon index) is reduced in IBD relative to healthy controls, most markedly in the HSCT and biotherapy cohorts. **(D)** Overlap of genera significantly altered relative to the healthy reference (FDR < 0.05) in each IBD cohort, showing substantial convergence across all three. **(E)** Effect sizes (log2 fold-change vs healthy) for the 22 genera significantly and concordantly altered in all three IBD cohorts, defining a reproducible core signature. **(F)** Relative abundance of the core signature genera (z-scored, log-transformed) across all 1,377 individual samples, grouped by health status and cohort.

To move beyond overall community-level differences and identify specific, reproducible taxonomic alterations, we performed differential abundance testing of each IBD cohort against the shared healthy reference and retained taxa that differed significantly from the healthy reference in all three IBD cohorts (FDR < 0.05), with a consistent direction of change **(Figure 5D, E).** This yielded a core signature of 22 genera that replicate across UC, HSCT, and biotherapy patients despite their different clinical contexts, therapeutic histories, and geographic origins (Barcelona, Paris, and Southern Germany). Most of these features represented depleted taxa previously associated with SCFA production, including *Fusicatenibacter, Gemmiger*, *Ruminococcus*, and *Coprococcus*, indicating that the reproducible core of IBD-associated dysbiosis is dominated by loss of butyrate-producing taxa. This depletion was mirrored by a smaller set of consistently enriched genera, most notably *Bacteroides, Clostridium* cluster XlVa, and the amino-acid-fermenting genus *Acidaminococcus.* These taxonomic differences may reflect altered microbial fermentation potential, although functional consequences were not directly assessed across cohorts **(Figure 5F).** The shared signature was predominantly characterized by depletion of taxa associated with fiber fermentation and SCFA production. Despite differences in clinical characteristics, treatment histories and geographical origins, 22 taxonomic features showed concordant alterations across the three IBD cohorts.

## Discussion

In this prospective study, patient-specific mucosal microbiota profiles persisted during biologic therapy despite modest changes in community composition. Inferred oxygen-tolerance composition shifted toward obligate anaerobes in CD, while fecal metabolomic profiles differed by disease phenotype and UC activity. Cross-cohort comparisons identified concordant taxonomic alterations across independent IBD populations.

### Disease-Specific Microbial Signatures and Clinical Context

Our biotherapy cohort achieved approximately 69% clinical remission rates, Clinical activity scores, endoscopic indices, and CRP concentrations generally decreased during follow-up. Despite the observed improvement in clinical indices, microbial communities revealed distinct disease-specific patterns that persisted throughout therapy. Both fecal and mucosal microbiota were dominated by Firmicutes and Bacteroidota, consistent with previous large-scale IBD investigations ^2,48,49^. Both fecal and mucosal analyses showed lower microbial diversity in CD than in UC, particularly in ileal CD. *Escherichia* was significantly enriched in CD, whereas *Faecalicoccus* was enriched in UC. Additional commensal genera, including *Faecalibacterium* and *Bifidobacterium*, showed exploratory differences between phenotypes. This pattern aligns with previous observations of increased *Enterobacteriaceae* abundance in CD ^19^ In contrast, UC patients retained higher abundances of genera associated with butyrate production, such as *Faecalibacterium* and *Roseburia,* as well as *Bifidobacterium*, which contributes to other microbial fermentation pathways ^50,51^. Disease localization was associated with pronounced differences in microbial composition and diversity. Ileal CD exhibited the lowest richness and Shannon effective diversity, and highest enrichment of inflammation-associated taxa including *Escherichia, Veillonella,* and *Clostridium*. This finding is consistent with previous reports showing more pronounced dysbiosis in ileal compared to colonic CD^52,53^. Notably, colonic CD mucosa more closely resembled UC than ileal CD, consistent with the distinct physiological niches of these anatomical regions and prior evidence of compositional overlap between colonic Crohn’s disease and UC ^54,55^. These results suggest that anatomical disease location contributes to microbial variation beyond the distinction between CD and UC.

### Longitudinal changes in inferred microbial oxygen tolerance

The longitudinal changes in inferred oxygen-tolerance composition are consistent with the ecological predictions of the oxygen hypothesis^14,56^. Pooled across time points, obligate anaerobes represented the majority of classified mucosal taxa in both CD and UC. Experimental studies have demonstrated that increased oxygen availability and inflammation-derived respiratory electron acceptors can favour the expansion of *Enterobacteriaceae*^57,58^ ^59^. In CD, the relative abundance of obligate anaerobes increased during follow-up, accompanied by a decline in facultative anaerobes. This trajectory was also evident at the individual-patient level, despite substantial inter-individual variation, indicating a gradual restructuring toward greater obligate anaerobe dominance over the course of treatment. Changes in microbial composition during anti-TNF treatment have also been reported in pediatric IBD cohorts ^60,61^.

The increase in the relative abundance of obligate anaerobes in CD was not significantly associated with concurrent mucosal inflammation. As oxygen tolerance was inferred from genus-level taxonomy, the present findings do not establish changes in intestinal oxygen availability or respiratory metabolism.

### Patient-Specific Stability and Longitudinal Microbial Variation

Although mucosal richness and Shannon effective diversity did not change significantly over the 12-month follow-up, overall community composition showed modest temporal changes that differed between CD and UC. CD patients also showed a trend toward greater distance from their baseline composition between W14 and W52, while no corresponding change was observed in UC. However, this difference in CD did not reach statistical significance. Together, these findings indicate that longitudinal changes in community composition occur without parallel changes in alpha diversity. Similar temporal and inter-individual variability have been reported in longitudinal IBD cohorts ^2,49,62^. At the same time, patient-specific microbial profiles persisted during follow-up, with samples from the same patient showing greater similarity than those from different patients. This observation is consistent with previous longitudinal IBD studies ^2,49,62^ and broader human microbiome studies ^63,64^ The degree of longitudinal stability nevertheless varied considerably between individuals: 52% of patients were classified as stable, whereas 24% were partially stable and 24% showed shifting profiles. The extent of longitudinal microbial stability varied between patients. Disease activity did not show an obvious relationship with the patient-specific clustering patterns, suggesting that activity status alone does not account for the observed longitudinal variation. This is consistent with the broader concept that microbiome trajectories in IBD can vary substantially between individuals ^9^, Overall, our findings indicate that mucosal microbial communities retain a measurable degree of patient-specific stability during biologic therapy while also undergoing modest and heterogeneous compositional changes over time. Previous studies have similarly reported persistence of microbiome alterations during IBD treatment ^65–67^. Whether the changes observed here reflect treatment effects, changes in disease state, or other longitudinal influences cannot be resolved from the present analysis.

### Metabolomic Differences by Disease Phenotype and Activity

Untargeted fecal metabolomics revealed differences associated with disease phenotype and UC activity that were not fully reflected in the taxonomic profiles. In CD, several bile acid- and fatty acid-related features differed in abundance compared with UC, consistent with previous reports of altered bile acid metabolism in IBD ^1,68^. Active UC exhibited elevated pro-inflammatory sphingolipids including platelet-activating factor and lactosylceramide, compounds with established roles in intestinal inflammation ^69,70^. Several bile acid-related features were more abundant in inactive UC, further supporting an association between fecal metabolic profiles and disease activity. These findings are consistent with previous reports of altered host–microbial metabolism in IBD ^5,71^. Metabolomic profiles showed clearer disease activity discrimination than microbial composition, particularly in UC, where corresponding taxonomic associations were less apparent. The presence of putatively annotated medication-associated compounds, particularly mesalazine and its acetylated metabolite, among the discriminating metabolomic features suggests that differences in treatment exposure may partly contribute to the observed separation between CD and UC. This highlights the importance of distinguishing disease-associated metabolic alterations from those related to therapeutic management.

### Multi-Omics Integration and Predictive Modeling

Supervised multi-omics integration showed greater discrimination between CD and UC in the metabolomic than in the microbial data layer. The contribution of features annotated as medication-associated compounds suggests that this discrimination may partly reflect differences in treatment exposure. In contrast, baseline microbial and metabolomic profiles did not significantly predict disease activity at W52 in permutation testing. Given the limited baseline sample size, the selected features should be considered exploratory. These findings are consistent with previous multi-omics studies demonstrating the relevance of microbial and metabolic alterations in IBD ^1,46,57^. However, the predictive value of the selected features for disease activity or treatment response remains uncertain and requires validation in larger independent cohorts.

### Shared microbial signatures across IBD cohorts

Comparison of our longitudinal biotherapy cohort with two independent IBD cohorts patients with UC and CD patients undergoing hematopoietic stem cell transplantation (HSCT) and a large population-based healthy reference (n = 817) identified a shared pattern of IBD-associated microbial alterations. A major strength of this analysis is that all four cohorts underwent DNA extraction, 16S rRNA gene sequencing, and bioinformatic processing at the same Core Facility Microbiome (TUM), using standardized laboratory and computational workflows. Unlike cross-cohort comparisons that integrate sequencing datasets generated using different laboratory protocols and analytical pipelines, this approach substantially reduces technical heterogeneity across cohorts. It therefore provides a more consistent basis for assessing the reproducibility of disease-associated microbial signatures across distinct patient populations. Beta-diversity analysis showed considerable inter-individual variability and substantial overlap between IBD and healthy samples, without clear separation of individual cohorts. Despite this variability, differential-abundance comparisons against the shared healthy reference identified 22 genus-level taxonomic features that were significantly and consistently altered across all three IBD cohorts (FDR < 0.05). These differences were observed across cohorts with distinct geographical origins (Barcelona, Paris, and Southern Germany), disease characteristics, and treatment histories. The shared signature was dominated by lower relative abundances of taxa previously associated with fiber fermentation and SCFA production, including *Fusicatenibacter*, *Gemmiger, Ruminococcus,* and *Coprococcus*, alongside higher abundances of selected taxa, notably *Bacteroides* and *Acidaminococcus*. This pattern parallels the depletion of commensal taxa observed within the biotherapy cohort.

Importantly, the consistency of these taxonomic alterations across independently recruited cohorts analyzed using the same wet-laboratory and computational procedures strengthens the evidence that these changes represent reproducible IBD-associated microbial patterns rather than differences arising from laboratory-specific processing. Shannon diversity was also lower in the HSCT and biotherapy cohorts than in the healthy reference and UC cohorts. Although differences in disease severity and treatment history may contribute to this pattern, their relative effects cannot be determined from the present comparison. While the standardized processing workflow substantially limits technical differences between cohorts, variation in clinical characteristics and pre-analytical sample collection conditions remains a potential source of heterogeneity.

Taken together, the identification of concordant taxonomic changes across these cohorts is particularly relevant given the substantial inter-individual variation typically observed in IBD microbiome studies. Rather than a single disease-defining organism, the shared signature primarily reflects depletion of multiple taxa associated with SCFA production. Whether these taxonomic differences correspond to reproducible changes in microbial metabolic activity or can serve as reliable biomarkers remain to be established through functional analyses and independent validation.

## Conclusions

Longitudinal microbiome profiling of IBD patients receiving biologic therapy revealed persistent patient-specific microbial characteristics and modest changes in mucosal community composition, despite no significant change in alpha diversity. In CD, the relative abundance of taxa classified as obligate anaerobes increased during follow-up, although this change was not significantly associated with concurrent mucosal inflammation. Fecal metabolomic profiles differed by disease phenotype and UC activity, with metabolome-driven discrimination between CD and UC supported by supervised multi-omics analysis. In contrast, baseline microbial and metabolic profiles did not significantly predict disease activity at week 52. Cross-cohort comparisons further identified 22 concordantly altered genus-level taxonomic features, predominantly reflecting depletion of taxa associated with SCFA production. Together, these findings highlight the complementary information provided by microbial and metabolic profiling and identify reproducible taxonomic patterns that warrant further functional investigation and clinical validation.

## Data availability

The demultiplexed reads for all 16S amplicon sequencing datasets from patients are available upon request Putative annotations of reported differential metabolomic features and DIABLO-selected microbial and metabolomic features are provided in Supplementary Tables S1–S3.

## Data Availability

Data supporting the findings of this study are available from the corresponding author upon reasonable request, subject to applicable ethical and data protection requirements. Summary results and metabolomic feature annotations are provided in the manuscript and supplementary materials. Previously published datasets are described in the respective original publications (links included below).

https://www.ncbi.nlm.nih.gov/bioproject/PRJNA565903

https://www.ncbi.nlm.nih.gov/bioproject/PRJNA701859

https://www.ebi.ac.uk/biostudies/studies/S-EPMC7599849

https://www.ncbi.nlm.nih.gov/bioproject/PRJNA701749

## Acknowledgements

This work was supported by the Leona and Harry Helmsley Charitable Trust (IBDOT Consortium). D.H. received funding by the Deutsche Forschungsgemeinschaft (DFG, German Research Foundation), SFB 1371 (Projektnummer 395357507; P01), and Priority Program SPP 1656. D.H. and M.A. received funding from the Helmsley Charitable Trust (IBDOT).

## Supplementary

**Figure S1.**
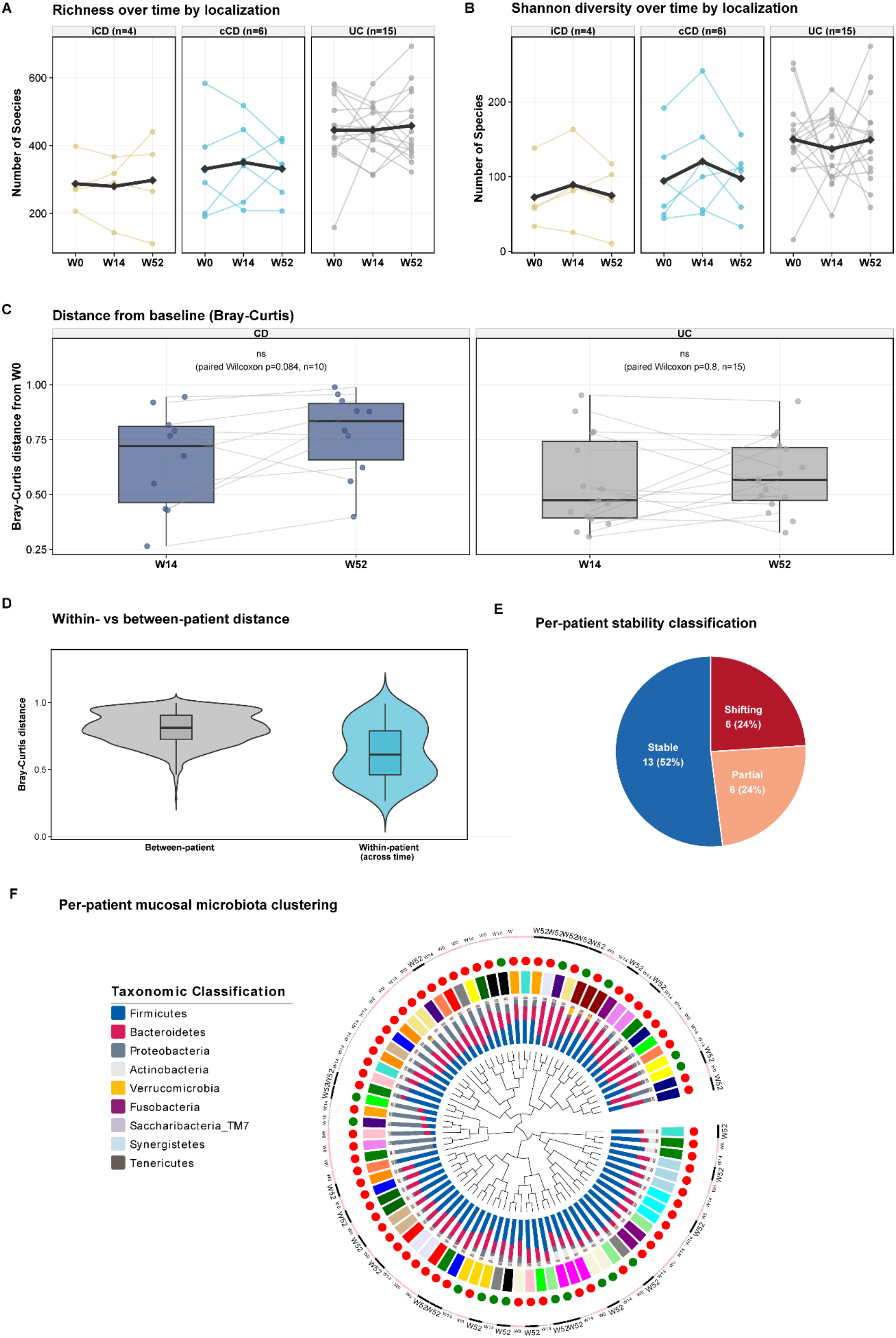
Longitudinal mucosal microbiota dynamics reveal stable alpha diversity, modest compositional drift, and patient-specific trajectory stability during biologic therapy. (A–B) Alpha diversity measures (richness and Shannon effective) in patients with mucosal biopsies at all three timepoints (W0, W14, W52), stratified by disease localization (iCD, cCD, UC). **(C)** Bray-Curtis distance from each patient’s own baseline (W0) sample at W14 and W52, stratified by disease phenotype (CD, UC) **(D)** Within-patient (across timepoints) versus between-patient Bray-Curtis distance across the full cohort. **(E)** Per-patient classification of mucosal trajectory stability across all three timepoints (stable, partially stable, or shifting), based on each patient’s consecutive-interval distance relative to the between-patient distance distribution. **(F)** Circular dendrogram of all mucosal samples across patients and timepoints, with rings indicating phylum-level composition, disease phenotype, and disease activity status; sample color denotes patient identity, illustrating the degree of patient-specific clustering across the cohort.

**Figure S2.**
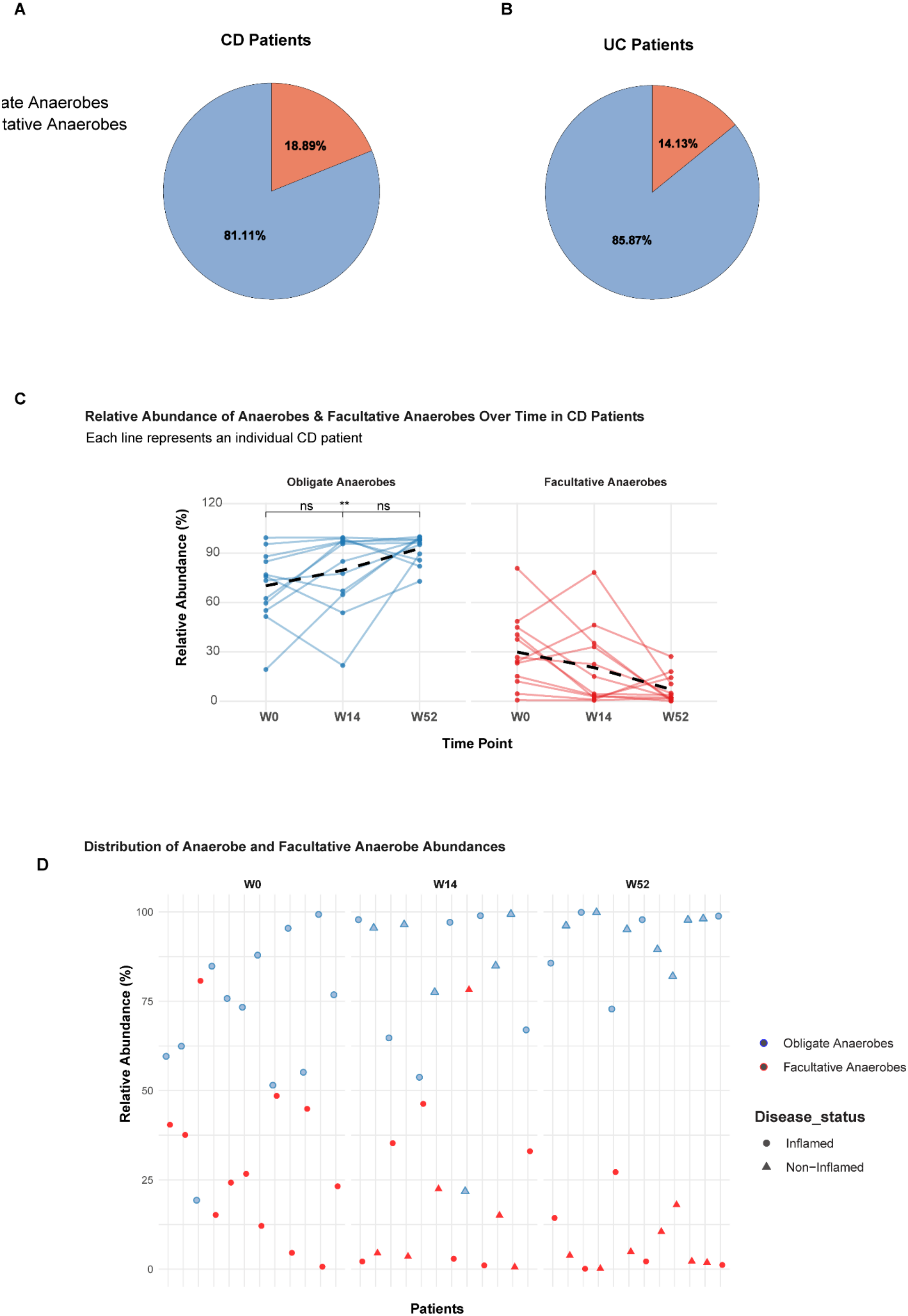
Longitudinal changes in inferred oxygen-tolerance composition during biologic therapy. **(A)** Distribution of oxygen-tolerance groups in CD patients, pooled across time points. **(B)** Corresponding distribution in UC patients. **(C)** Longitudinal trajectories of individual CD patients across W0, W14, and W52 **(D)** Inflammation status of individual CD patients across W0, W14, and W52, with patients undergoing a change in inflammation status outlined.

**Supplementary Figure S3.**
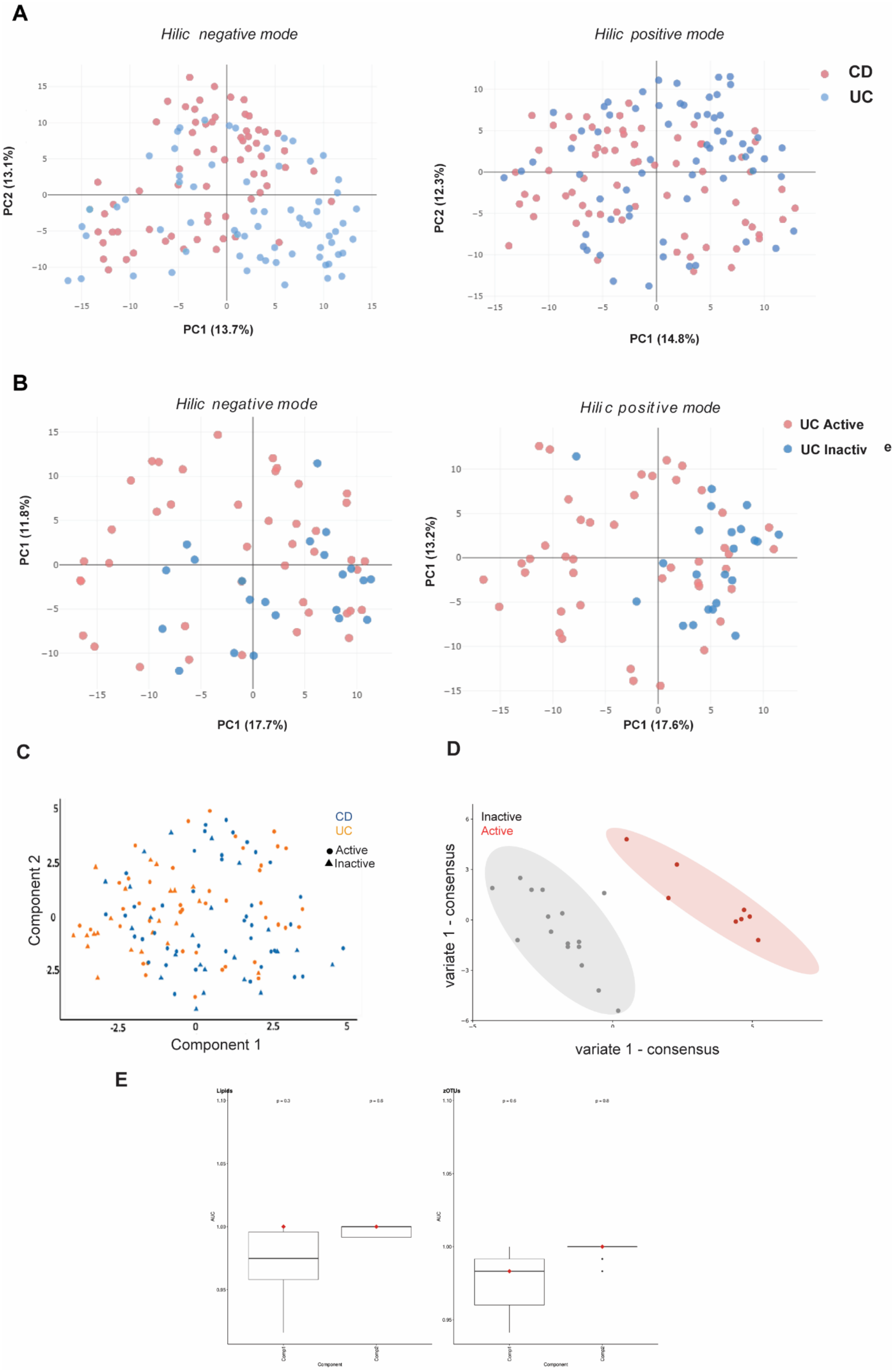
Metabolomic profiling and multi-omics analyses of disease phenotype and activity. **(A)** Principal component analysis (PCA) of fecal metabolomic profiles in HILIC negative and positive ionization modes, colored by disease phenotype (CD and UC). **(B)** PCA of fecal metabolomic profiles in HILIC negative and positive ionization modes, colored by disease activity in UC (active and inactive). **(C)** Unsupervised MOFA2 ordination of combined fecal microbiome and metabolome data, colored by disease phenotype and shaped by disease activity. **(D)** Supervised DIABLO ordination of baseline microbial and metabolic profiles according to disease activity at week 52. **(E)** Permutation-based evaluation of the DIABLO model shown in (D). Observed AUC values are compared with permutation-derived distributions for the microbial and metabolomic layers. None of the observed AUC values reached statistical significance (p = 0.3–0.8).

## Supplementary Tables

**Supplementary Table S1.**
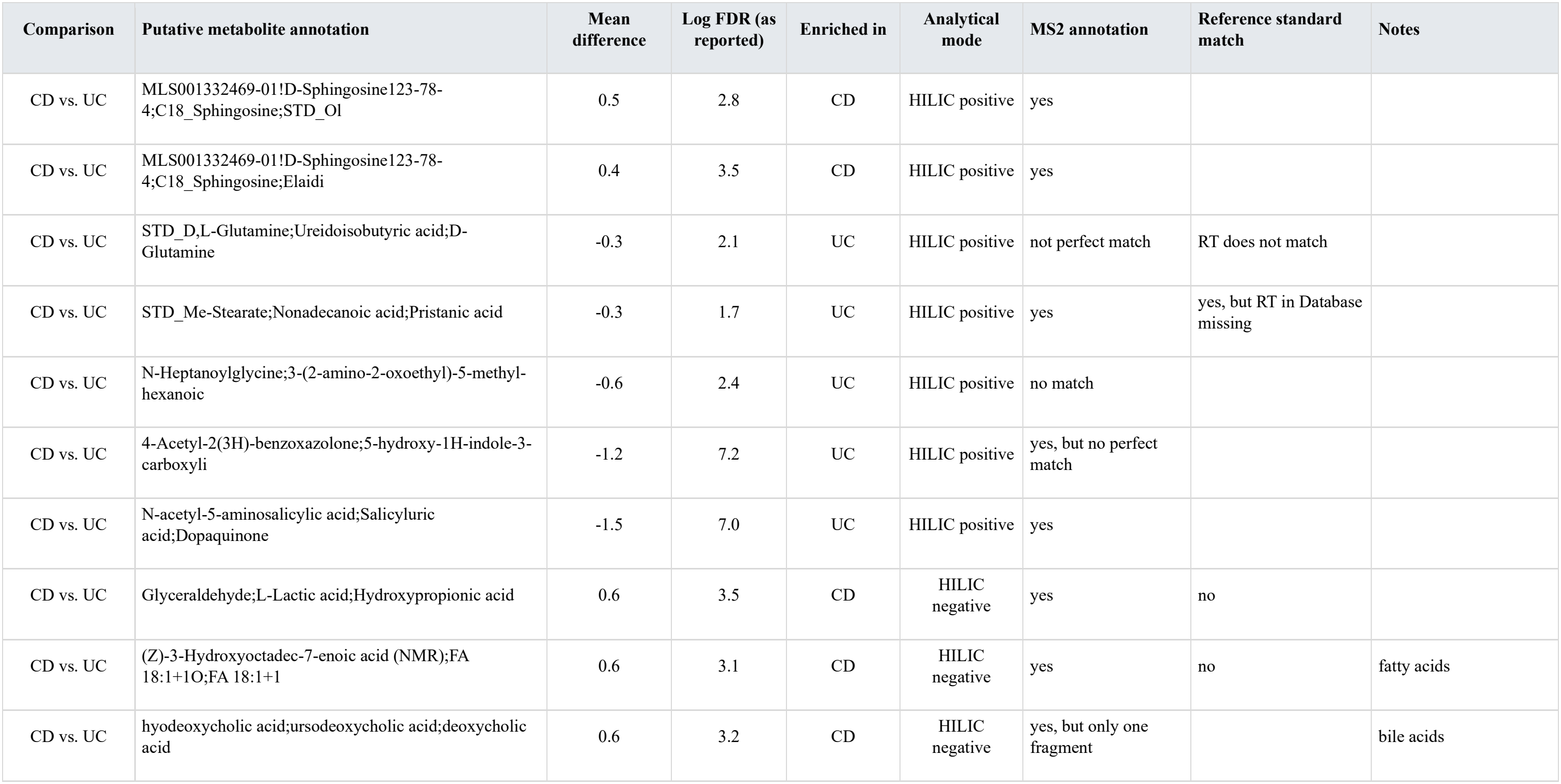
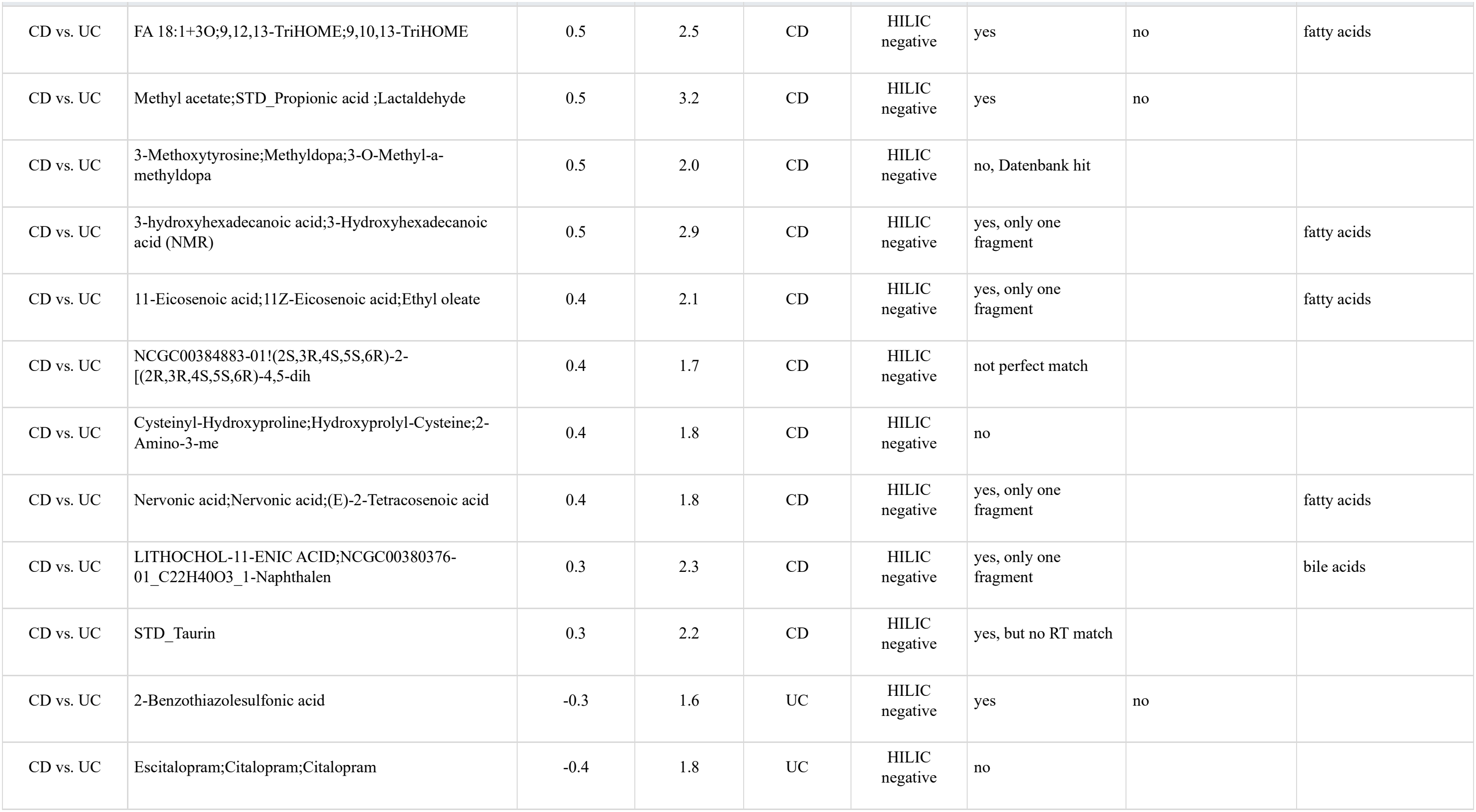
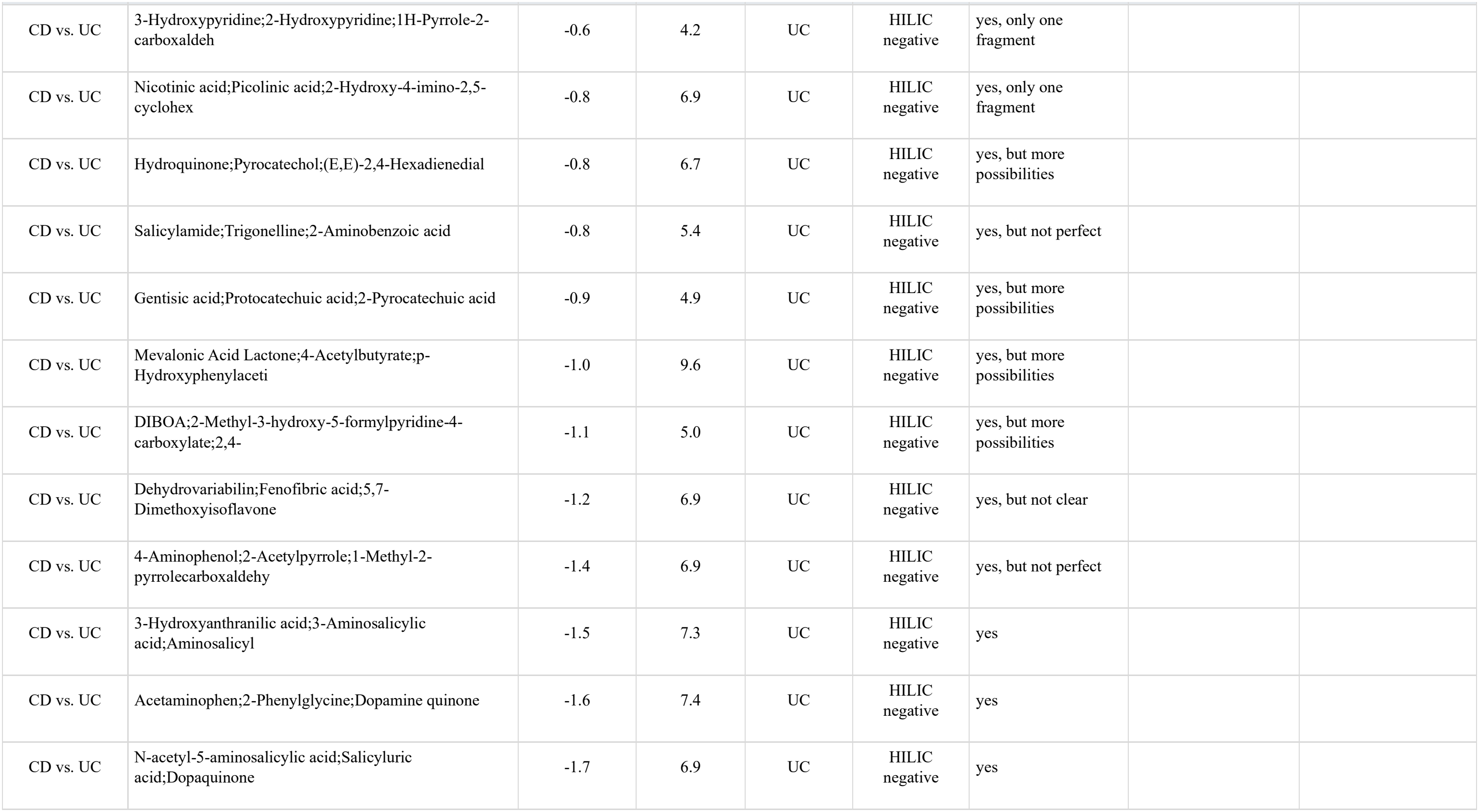
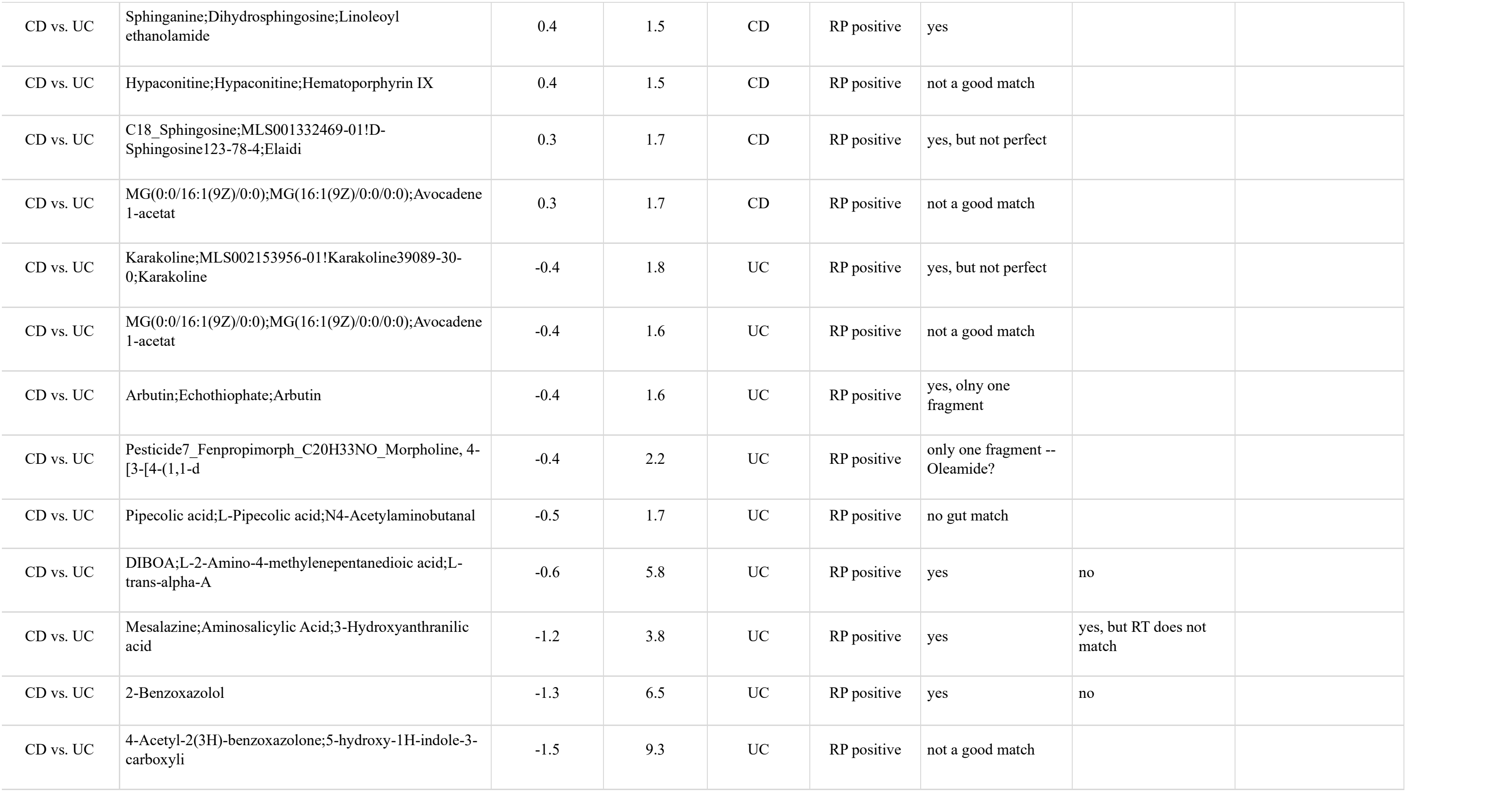
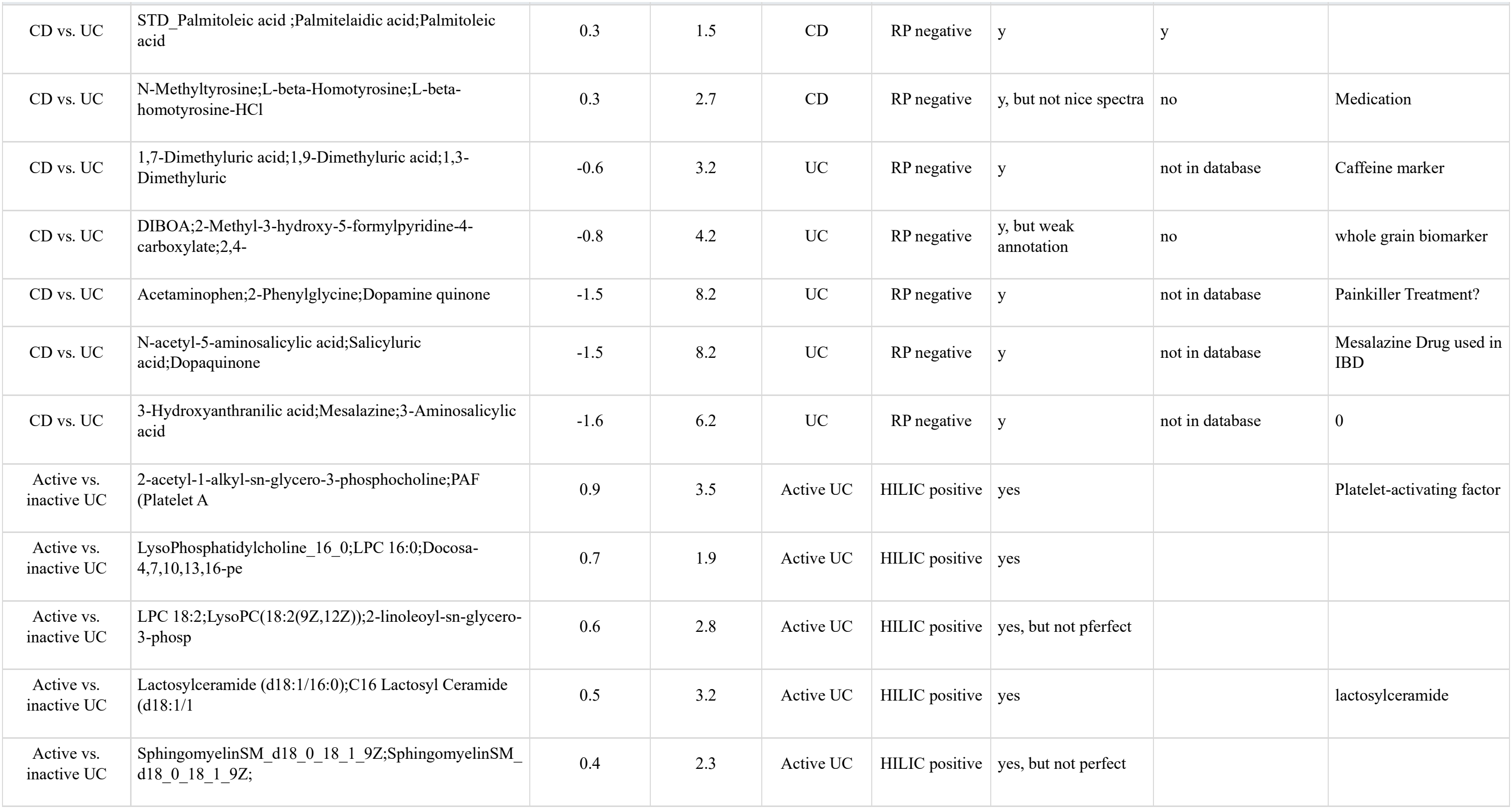
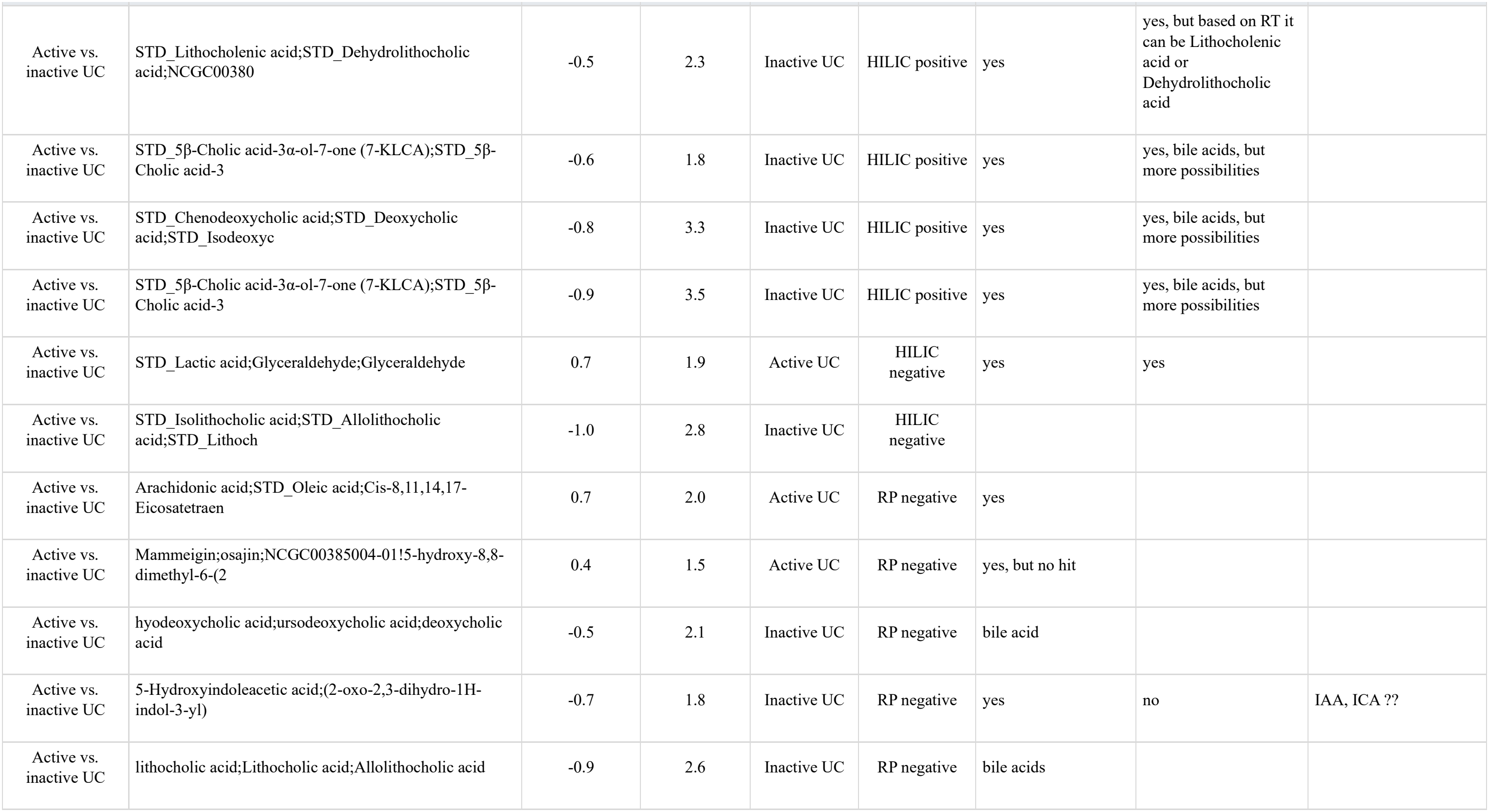
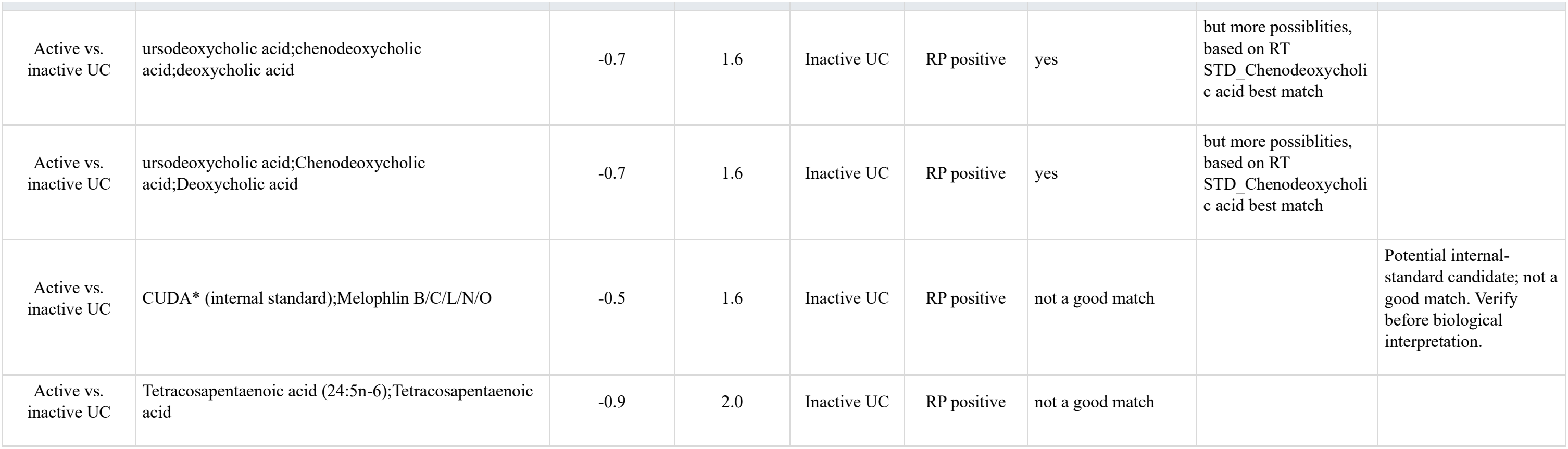
Differential fecal metabolomic features by IBD phenotype and UC activity.

| **Comparison** | **Putative metabolite annotation** | **Mean difference** | **Log FDR (as reported)** | **Enriched in** | **Analytical mode** | **MS2 annotation** | **Reference standard match** | **Notes** |
|---|---|---|---|---|---|---|---|---|
| CD vs. UC | MLS001332469-01!D-Sphingosine123-78-4;C18_Sphingosine;STD_Ol | 0.5 | 2.8 | CD | HILIC positive | yes |  |  |
| CD vs. UC | MLS001332469-01!D-Sphingosine123-78-4;C18_Sphingosine;Elaidi | 0.4 | 3.5 | CD | HILIC positive | yes |  |  |
| CD vs. UC | STD_D,L-Glutamine;Ureidoisobutyric acid;D-Glutamine | -0.3 | 2.1 | UC | HILIC positive | not perfect match | RT does not match |  |
| CD vs. UC | STD_Me-Stearate;Nonadecanoic acid;Pristanic acid | -0.3 | 1.7 | UC | HILIC positive | yes | yes, but RT in Database missing |  |
| CD vs. UC | N-Heptanoylglycine;3-(2-amino-2-oxoethyl)-5-methyl-hexanoic | -0.6 | 2.4 | UC | HILIC positive | no match |  |  |
| CD vs. UC | 4-Acetyl-2(3H)-benzoxazolone;5-hydroxy-1H-indole-3-carboxyli | -1.2 | 7.2 | UC | HILIC positive | yes, but no perfect match |  |  |
| CD vs. UC | N-acetyl-5-aminosalicylic acid;Salicyluric acid;Dopaquinone | -1.5 | 7.0 | UC | HILIC positive | yes |  |  |
| CD vs. UC | Glyceraldehyde;L-Lactic acid;Hydroxypropionic acid | 0.6 | 3.5 | CD | HILIC negative | yes | no |  |
| CD vs. UC | (Z)-3-Hydroxyoctadec-7-enoic acid (NMR);FA 18:1+1O;FA 18:1+1 | 0.6 | 3.1 | CD | HILIC negative | yes | no | fatty acids |
| CD vs. UC | hyodeoxycholic acid;ursodeoxycholic acid;deoxycholic acid | 0.6 | 3.2 | CD | HILIC negative | yes, but only one fragment |  | bile acids |
| CD vs. UC | FA 18:1+3O;9,12,13-TriHOME;9,10,13-TriHOME | 0.5 | 2.5 | CD | HILIC negative | yes | no | fatty acids |
| CD vs. UC | Methyl acetate;STD_Propionic acid ;Lactaldehyde | 0.5 | 3.2 | CD | HILIC negative | yes | no |  |
| CD vs. UC | 3-Methoxytyrosine;Methyldopa;3-O-Methyl-a-methyldopa | 0.5 | 2.0 | CD | HILIC negative | no, Datenbank hit |  |  |
| CD vs. UC | 3-hydroxyhexadecanoic acid;3-Hydroxyhexadecanoic acid (NMR) | 0.5 | 2.9 | CD | HILIC negative | yes, only one fragment |  | fatty acids |
| CD vs. UC | 11-Eicosenoic acid;11Z-Eicosenoic acid;Ethyl oleate | 0.4 | 2.1 | CD | HILIC negative | yes, only one fragment |  | fatty acids |
| CD vs. UC | NCGC00384883-01!(2S,3R,4S,5S,6R)-2-[(2R,3R,4S,5S,6R)-4,5-dih | 0.4 | 1.7 | CD | HILIC negative | not perfect match |  |  |
| CD vs. UC | Cysteinyl-Hydroxyproline;Hydroxyprolyl-Cysteine;2-Amino-3-me | 0.4 | 1.8 | CD | HILIC negative | no |  |  |
| CD vs. UC | Nervonic acid;Nervonic acid;(E)-2-Tetracosenoic acid | 0.4 | 1.8 | CD | HILIC negative | yes, only one fragment |  | fatty acids |
| CD vs. UC | LITHOCHOL-11-ENIC ACID;NCGC00380376-01_C22H40O3_1-Naphthalen | 0.3 | 2.3 | CD | HILIC negative | yes, only one fragment |  | bile acids |
| CD vs. UC | STD_Taurin | 0.3 | 2.2 | CD | HILIC negative | yes, but no RT match |  |  |
| CD vs. UC | 2-Benzothiazolesulfonic acid | -0.3 | 1.6 | UC | HILIC negative | yes | no |  |
| CD vs. UC | Escitalopram;Citalopram;Citalopram | -0.4 | 1.8 | UC | HILIC negative | no |  |  |
| CD vs. UC | 3-Hydroxypyridine;2-Hydroxypyridine;1H-Pyrrole-2-carboxaldeh | -0.6 | 4.2 | UC | HILIC negative | yes, only one fragment |  |  |
| CD vs. UC | Nicotinic acid;Picolinic acid;2-Hydroxy-4-imino-2,5-cyclohex | -0.8 | 6.9 | UC | HILIC negative | yes, only one fragment |  |  |
| CD vs. UC | Hydroquinone;Pyrocatechol;(E,E)-2,4-Hexadienedial | -0.8 | 6.7 | UC | HILIC negative | yes, but more possibilities |  |  |
| CD vs. UC | Salicylamide;Trigonelline;2-Aminobenzoic acid | -0.8 | 5.4 | UC | HILIC negative | yes, but not perfect |  |  |
| CD vs. UC | Gentisic acid;Protocatechuic acid;2-Pyrocatechuic acid | -0.9 | 4.9 | UC | HILIC negative | yes, but more possibilities |  |  |
| CD vs. UC | Mevalonic Acid Lactone;4-Acetylbutyrate;p-Hydroxyphenylaceti | -1.0 | 9.6 | UC | HILIC negative | yes, but more possibilities |  |  |
| CD vs. UC | DIBOA;2-Methyl-3-hydroxy-5-formylpyridine-4-carboxylate;2,4- | -1.1 | 5.0 | UC | HILIC negative | yes, but more possibilities |  |  |
| CD vs. UC | Dehydrovariabilin;Fenofibric acid;5,7-Dimethoxyisoflavone | -1.2 | 6.9 | UC | HILIC negative | yes, but not clear |  |  |
| CD vs. UC | 4-Aminophenol;2-Acetylpyrrole;1-Methyl-2-pyrrolecarboxaldehy | -1.4 | 6.9 | UC | HILIC negative | yes, but not perfect |  |  |
| CD vs. UC | 3-Hydroxyanthranilic acid;3-Aminosalicylic acid;Aminosalicyl | -1.5 | 7.3 | UC | HILIC negative | yes |  |  |
| CD vs. UC | Acetaminophen;2-Phenylglycine;Dopamine quinone | -1.6 | 7.4 | UC | HILIC negative | yes |  |  |
| CD vs. UC | N-acetyl-5-aminosalicylic acid;Salicyluric acid;Dopaquinone | -1.7 | 6.9 | UC | HILIC negative | yes |  |  |
| CD vs. UC | Sphinganine;Dihydrosphingosine;Linoleoyl ethanolamide | 0.4 | 1.5 | CD | RP positive | yes |  |  |
| CD vs. UC | Hypaconitine;Hypaconitine;Hematoporphyrin IX | 0.4 | 1.5 | CD | RP positive | not a good match |  |  |
| CD vs. UC | C18_Sphingosine;MLS001332469-01!D-Sphingosine123-78-4;Elaidi | 0.3 | 1.7 | CD | RP positive | yes, but not perfect |  |  |
| CD vs. UC | MG(0:0/16:1(9Z)/0:0);MG(16:1(9Z)/0:0/0:0);Avocadene 1-acetat | 0.3 | 1.7 | CD | RP positive | not a good match |  |  |
| CD vs. UC | Karakoline;MLS002153956-01!Karakoline39089-30-0;Karakoline | -0.4 | 1.8 | UC | RP positive | yes, but not perfect |  |  |
| CD vs. UC | MG(0:0/16:1(9Z)/0:0);MG(16:1(9Z)/0:0/0:0);Avocadene 1-acetat | -0.4 | 1.6 | UC | RP positive | not a good match |  |  |
| CD vs. UC | Arbutin;Echothiophate;Arbutin | -0.4 | 1.6 | UC | RP positive | yes, olny one fragment |  |  |
| CD vs. UC | Pesticide7_Fenpropimorph_C20H33NO_Morpholine, 4-[3-[4-(1,1-d | -0.4 | 2.2 | UC | RP positive | only one fragment -- Oleamide? |  |  |
| CD vs. UC | Pipecolic acid;L-Pipecolic acid;N4-Acetylaminobutanal | -0.5 | 1.7 | UC | RP positive | no gut match |  |  |
| CD vs. UC | DIBOA;L-2-Amino-4-methylenepentanedioic acid;L-trans-alpha-A | -0.6 | 5.8 | UC | RP positive | yes | no |  |
| CD vs. UC | Mesalazine;Aminosalicylic Acid;3-Hydroxyanthranilic acid | -1.2 | 3.8 | UC | RP positive | yes | yes, but RT does not match |  |
| CD vs. UC | 2-Benzoxazolol | -1.3 | 6.5 | UC | RP positive | yes | no |  |
| CD vs. UC | 4-Acetyl-2(3H)-benzoxazolone;5-hydroxy-1H-indole-3-carboxyli | -1.5 | 9.3 | UC | RP positive | not a good match |  |  |
| CD vs. UC | STD_Palmitoleic acid ;Palmitelaidic acid;Palmitoleic acid | 0.3 | 1.5 | CD | RP negative | y | y |  |
| CD vs. UC | N-Methyltyrosine;L-beta-Homotyrosine;L-beta-homotyrosine-HCl | 0.3 | 2.7 | CD | RP negative | y, but not nice spectra | no | Medication |
| CD vs. UC | 1,7-Dimethyluric acid;1,9-Dimethyluric acid;1,3-Dimethyluric | -0.6 | 3.2 | UC | RP negative | y | not in database | Caffeine marker |
| CD vs. UC | DIBOA;2-Methyl-3-hydroxy-5-formylpyridine-4-carboxylate;2,4- | -0.8 | 4.2 | UC | RP negative | y, but weak annotation | no | whole grain biomarker |
| CD vs. UC | Acetaminophen;2-Phenylglycine;Dopamine quinone | -1.5 | 8.2 | UC | RP negative | y | not in database | Painkiller Treatment? |
| CD vs. UC | N-acetyl-5-aminosalicylic acid;Salicyluric acid;Dopaquinone | -1.5 | 8.2 | UC | RP negative | y | not in database | Mesalazine Drug used in IBD |
| CD vs. UC | 3-Hydroxyanthranilic acid;Mesalazine;3-Aminosalicylic acid | -1.6 | 6.2 | UC | RP negative | y | not in database | 0 |
| Active vs. inactive UC | 2-acetyl-1-alkyl-sn-glycero-3-phosphocholine;PAF (Platelet A | 0.9 | 3.5 | Active UC | HILIC positive | yes |  | Platelet-activating factor |
| Active vs. inactive UC | LysoPhosphatidylcholine_16_0;LPC 16:0;Docosa-4,7,10,13,16-pe | 0.7 | 1.9 | Active UC | HILIC positive | yes |  |  |
| Active vs. inactive UC | LPC 18:2;LysoPC(18:2(9Z,12Z));2-linoleoyl-sn-glycero-3-phosp | 0.6 | 2.8 | Active UC | HILIC positive | yes, but not pferfect |  |  |
| Active vs. inactive UC | Lactosylceramide (d18:1/16:0);C16 Lactosyl Ceramide (d18:1/1 | 0.5 | 3.2 | Active UC | HILIC positive | yes |  | lactosylceramide |
| Active vs. inactive UC | SphingomyelinSM_d18_0_18_1_9Z;SphingomyelinSM_d18_0_18_1_9Z; | 0.4 | 2.3 | Active UC | HILIC positive | yes, but not perfect |  |  |
| Active vs. inactive UC | STD_Lithocholenic acid;STD_Dehydrolithocholic acid;NCGC00380 | -0.5 | 2.3 | Inactive UC | HILIC positive | yes | yes, but based on RT it can be Lithocholenic acid or Dehydrolithocholic acid |  |
| Active vs. inactive UC | STD_5β-Cholic acid-3α-ol-7-one (7-KLCA);STD_5β-Cholic acid-3 | -0.6 | 1.8 | Inactive UC | HILIC positive | yes | yes, bile acids, but more possibilities |  |
| Active vs. inactive UC | STD_Chenodeoxycholic acid;STD_Deoxycholic acid;STD_Isodeoxyc | -0.8 | 3.3 | Inactive UC | HILIC positive | yes | yes, bile acids, but more possibilities |  |
| Active vs. inactive UC | STD_5β-Cholic acid-3α-ol-7-one (7-KLCA);STD_5β-Cholic acid-3 | -0.9 | 3.5 | Inactive UC | HILIC positive | yes | yes, bile acids, but more possibilities |  |
| Active vs. inactive UC | STD_Lactic acid;Glyceraldehyde;Glyceraldehyde | 0.7 | 1.9 | Active UC | HILIC negative | yes | yes |  |
| Active vs. inactive UC | STD_Isolithocholic acid;STD_Allolithocholic acid;STD_Lithoch | -1.0 | 2.8 | Inactive UC | HILIC negative |  |  |  |
| Active vs. inactive UC | Arachidonic acid;STD_Oleic acid;Cis-8,11,14,17-Eicosatetraen | 0.7 | 2.0 | Active UC | RP negative | yes |  |  |
| Active vs. inactive UC | Mammeigin;osajin;NCGC00385004-01!5-hydroxy-8,8-dimethyl-6-(2 | 0.4 | 1.5 | Active UC | RP negative | yes, but no hit |  |  |
| Active vs. inactive UC | hyodeoxycholic acid;ursodeoxycholic acid;deoxycholic acid | -0.5 | 2.1 | Inactive UC | RP negative | bile acid |  |  |
| Active vs. inactive UC | 5-Hydroxyindoleacetic acid;(2-oxo-2,3-dihydro-1H-indol-3-yl) | -0.7 | 1.8 | Inactive UC | RP negative | yes | no | IAA, ICA ?? |
| Active vs. inactive UC | lithocholic acid;Lithocholic acid;Allolithocholic acid | -0.9 | 2.6 | Inactive UC | RP negative | bile acids |  |  |
| Active vs. inactive UC | ursodeoxycholic acid;chenodeoxycholic acid;deoxycholic acid | -0.7 | 1.6 | Inactive UC | RP positive | yes | but more possiblities, based on RT STD_Chenodeoxycholic acid best match |  |
| Active vs. inactive UC | ursodeoxycholic acid;Chenodeoxycholic acid;Deoxycholic acid | -0.7 | 1.6 | Inactive UC | RP positive | yes | but more possiblities, based on RT STD_Chenodeoxycholic acid best match |  |
| Active vs. inactive UC | CUDA* (internal standard);Melophlin B/C/L/N/O | -0.5 | 1.6 | Inactive UC | RP positive | not a good match |  | Potential internal-standard candidate; not a good match. Verify before biological interpretation. |
| Active vs. inactive UC | Tetracosapentaenoic acid (24:5n-6);Tetracosapentaenoic acid | -0.9 | 2.0 | Inactive UC | RP positive | not a good match |  |  |

**Supplementary Table S2A.** Metabolomic features selected by DIABLO for CD versus UC discrimination.

| **Feature ID** | **Putative MS1 annotation** | **MS2 annotation flag** |
|---|---|---|
| hilicPos_ID328 | 4-Acetyl-2(3H)-benzoxazolone;5-hydroxy-1H-indole-3-carboxyli | + |
| hilicPos_ID405 | N-acetyl-5-aminosalicylic acid;Salicyluric acid;Dopaquinone | + |
| hilicPos_ID825 | Clitocine | NA |
| hilicPos_ID1072 | Benzomalvin B_120255;Benzomalvin B_120255;NCGC00384901-01_C2 | NA |
| hilicNeg_ID91 | NA | NA |
| hilicNeg_ID93 | 4-Aminophenol;2-Acetylpyrrole;1-Methyl-2-pyrrolecarboxaldehy | + |
| hilicNeg_ID120 | Niacinamide;2-Acetylpyrazine | NA |
| hilicNeg_ID173 | Salicylamide;Trigonelline;2-Aminobenzoic acid | + |
| hilicNeg_ID223 | Acetaminophen;2-Phenylglycine;Dopamine quinone | + |
| hilicNeg_ID230 | Mevalonic Acid Lactone;4-Acetylbutyrate;p-Hydroxyphenylaceti | + |
| hilicNeg_ID232 | 3-Hydroxyanthranilic acid;3-Aminosalicylic acid;Aminosalicyl | + |
| hilicNeg_ID236 | Gentisic acid;Protocatechuic acid;2-Pyrocatechuic acid | + |
| hilicNeg_ID392 | N-acetyl-5-aminosalicylic acid;Salicyluric acid;Dopaquinone | + |
| hilicNeg_ID399 | N-(4-hydroxyphenyl)ethoxycarbothioamide | NA |
| hilicNeg_ID430 | Hydroxyphenylacetylglycine;3-Carbamoyl-2-phenylpropionic aci | NA |
| hilicNeg_ID773 | 3,5,6,7-tetrahydroxy-2-(4-hydroxy-3-methoxyphenyl)-8aH-chrom | NA |
| rpPos_ID232 | 2-Benzoxazolol | + |
| rpPos_ID323 | Mesalazine;Aminosalicylic Acid;3-Hydroxyanthranilic acid | + |
| rpPos_ID326 | 1-(2-Thienyl)-1-butanone;1-(5-Methyl-2-thienyl)-1-propanone; | NA |
| rpPos_ID449 | 4-Hydroxynonenal;2,4-Nonanedione;2-Nonenoic acid | NA |
| rpPos_ID559 | NA | NA |
| rpNeg_ID42 | 4-Aminophenol;2-Acetylpyrrole;1-Methyl-2-pyrrolecarboxaldehy | NA |
| rpNeg_ID144 | Acetaminophen;2-Phenylglycine;Dopamine quinone | + |
| rpNeg_ID160 | 3-Hydroxyanthranilic acid;Mesalazine;3-Aminosalicylic acid | + |
| rpNeg_ID306 | N-acetyl-5-aminosalicylic acid;Salicyluric acid;Dopaquinone | + |
| rpNeg_ID382 | Hydroxyphenylacetylglycine;3-Carbamoyl-2-phenylpropionic aci | NA |
| rpNeg_ID392 | N-Methylcalystegine B2;N-lactoyl-Valine;1-hydroxyhexanoylgly | NA |
| rpNeg_ID1521 | Bendroflumethiazide;4-Mercaptobutyl glucosinolate;3-Methylth | NA |

**Supplementary Table S2B.** Microbial features selected by DIABLO for CD versus UC discrimination.

|  |  |  |  |  |  |  |
|---|---|---|---|---|---|---|
| Zotu102 | Bacteria | Proteobacteria | Gammaproteobacteria | Enterobacteriales | Enterobacteriaceae | Escherichia/Shigella |
| Zotu1 | Bacteria | Proteobacteria | Gammaproteobacteria | Enterobacteriales | Enterobacteriaceae | Escherichia/Shigella |
| Zotu17 | Bacteria | Proteobacteria | Gammaproteobacteria | Enterobacteriales | Enterobacteriaceae | Escherichia/Shigella |
| Zotu2 | Bacteria | Proteobacteria | Gammaproteobacteria | Enterobacteriales | Enterobacteriaceae | Escherichia/Shigella |
| Zotu10 | Bacteria | Proteobacteria | Gammaproteobacteria | Enterobacteriales | Enterobacteriaceae | Escherichia/Shigella |
| Zotu24 | Bacteria | Proteobacteria | Gammaproteobacteria | Enterobacteriales | Enterobacteriaceae | Escherichia/Shigella |
| Zotu106 | Bacteria | Proteobacteria | Gammaproteobacteria | Enterobacteriales | Enterobacteriaceae | Escherichia/Shigella |

**Supplementary Table S3A.** Exploratory baseline metabolomic features selected by DIABLO for prediction of W52 activity.

| **Feature ID** | **Putative MS1 annotation** | **MS2 annotation flag** |
|---|---|---|
| hilicPos_ID766 | 1,6-Dimethoxypyrene;Hydroxyprolyl-Methionine;Methionyl-Hydro | NA |
| hilicPos_ID802 | NA | NA |
| hilicPos_ID869 | NA | NA |
| hilicPos_ID899 | monolinolein;MG(0:0/18:2(9Z,12Z)/0:0);MG(18:2(9Z,12Z)/0:0/0: | + |
| hilicPos_ID1491 | NCGC00160302-01!BELLADONNINE;NCGC00160302-01!BELLADONNINE;NC | NA |
| hilicNeg_ID797 | Polyoxyethylene 40 monostearate;2(R)-hydroxyicosanoic acid;1 | NA |
| hilicNeg_ID922 | lithocholic acid;Lithocholic acid;Allolithocholic acid | + |
| hilicNeg_ID1093 | NA | NA |
| hilicNeg_ID1729 | PC(15:0/16:1(9Z));PC(16:1(9Z)/15:0);PE(14:0/20:1(11Z)) | NA |
| hilicNeg_ID1875 | 1,2-Di-O-palmitoyl-3-O-(6-sulfoquinovopyranosyl)glycerol | NA |
| rpPos_ID109 | Hydrogen phosphate;Acetic acid;Glycolaldehyde | NA |
| rpPos_ID187 | NA | NA |
| rpPos_ID838 | 3-Methylcyclopentadecanone;(±)-2-Dodecylcyclobutanone;Hexade | NA |
| rpPos_ID1000 | Palmitic acid;Trimethyltridecanoic acid;Isopalmitic acid | NA |
| rpPos_ID1537 | NA | NA |
| rpPos_ID1731 | NCGC00186665-03!2,3-dihydroxypropyl hexadecanoate;NCGC001866 | + |
| rpPos_ID1950 | MG(0:0/16:0/0:0);MG(16:0/0:0/0:0);MG(i-16:0/0:0/0:0) | NA |
| rpPos_ID1971 | Isopropamide;Leukotriene B4;5(S)-Hydroperoxyeicosatetraenoic | NA |
| rpPos_ID2466 | Pentadecanoylcarnitine;12-Ketodeoxycholic acid;7-Hydroxy-3-o | NA |
| rpPos_ID3631 | NCGC00380672-01!2-[3-(6-acetyloxy-2-hydroxy-6-methyl-3-oxohe | NA |
| rpNeg_ID480 | Pesticide3_Fluometuron_C10H11F3N2O_Urea, N,N-dimethyl-N'-[3- | NA |
| rpNeg_ID1412 | MMV020321;Trehalose-6-Phosphate;7-chloro-2-(3,4-dimethoxyphe | + |

**Supplementary Table S3B.**
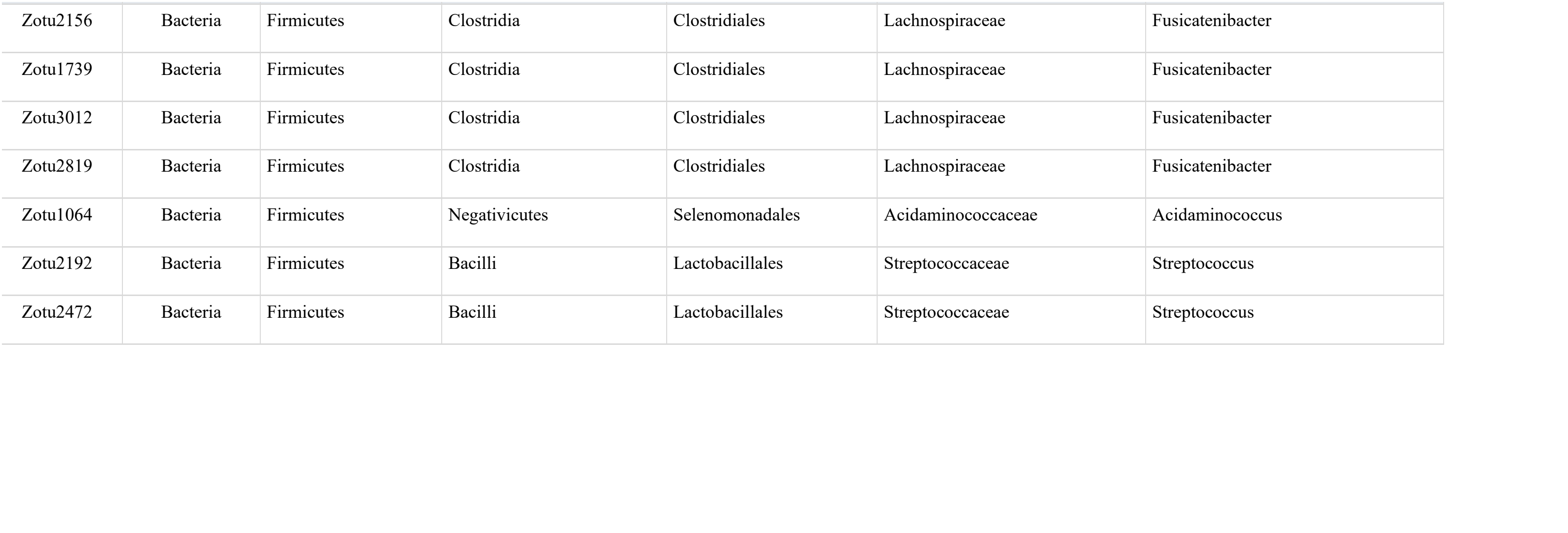
Exploratory baseline microbial features selected by DIABLO for prediction of W52 activity.

