## Supplementary figures and images for "Longitudinal and spatial microbiome profiling reveals patient-specific bacterial and metabolite signatures in response to therapy across IBD cohorts"

### Supplementary Figure 1

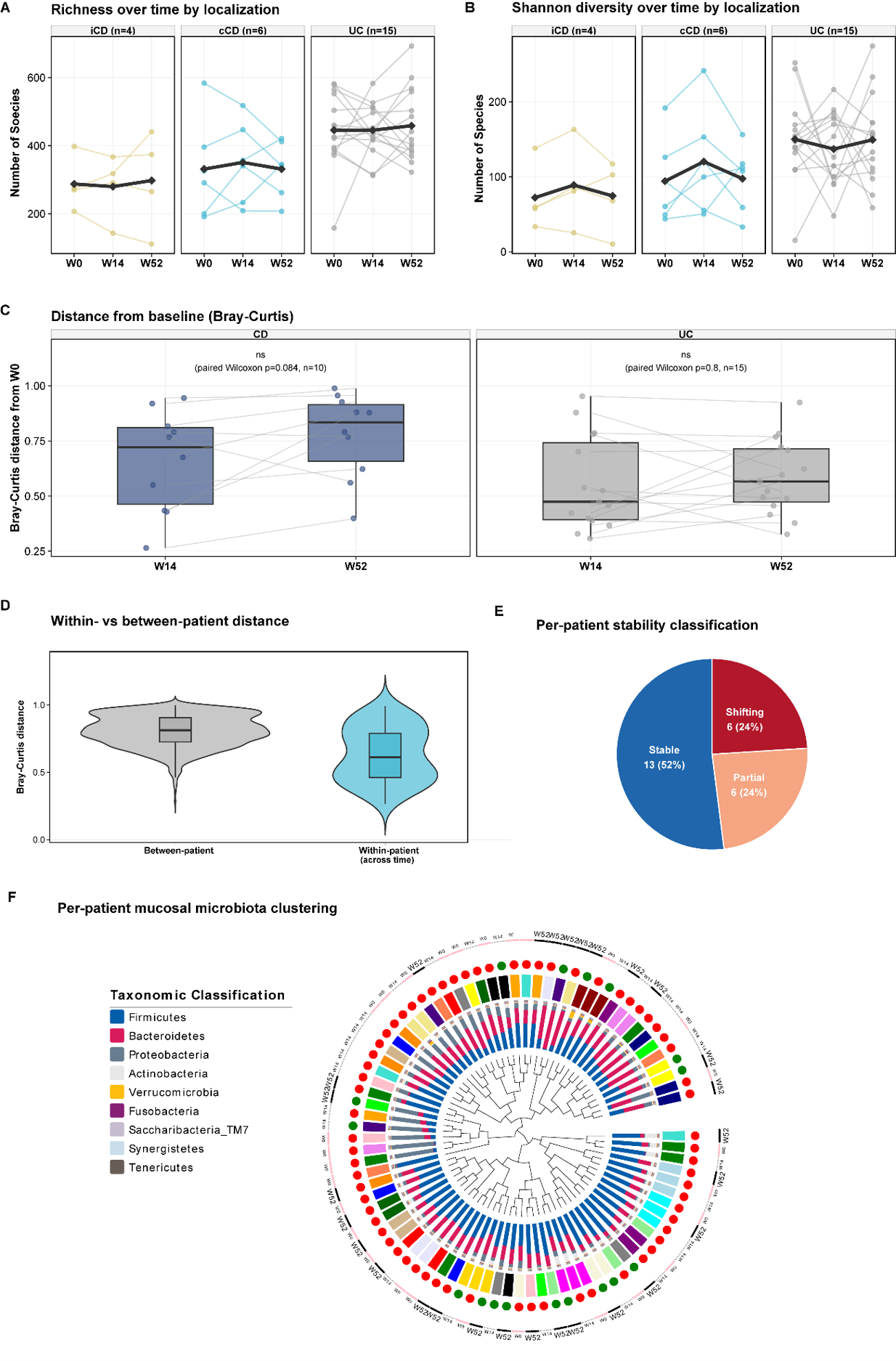

### Supplementary Figure 2

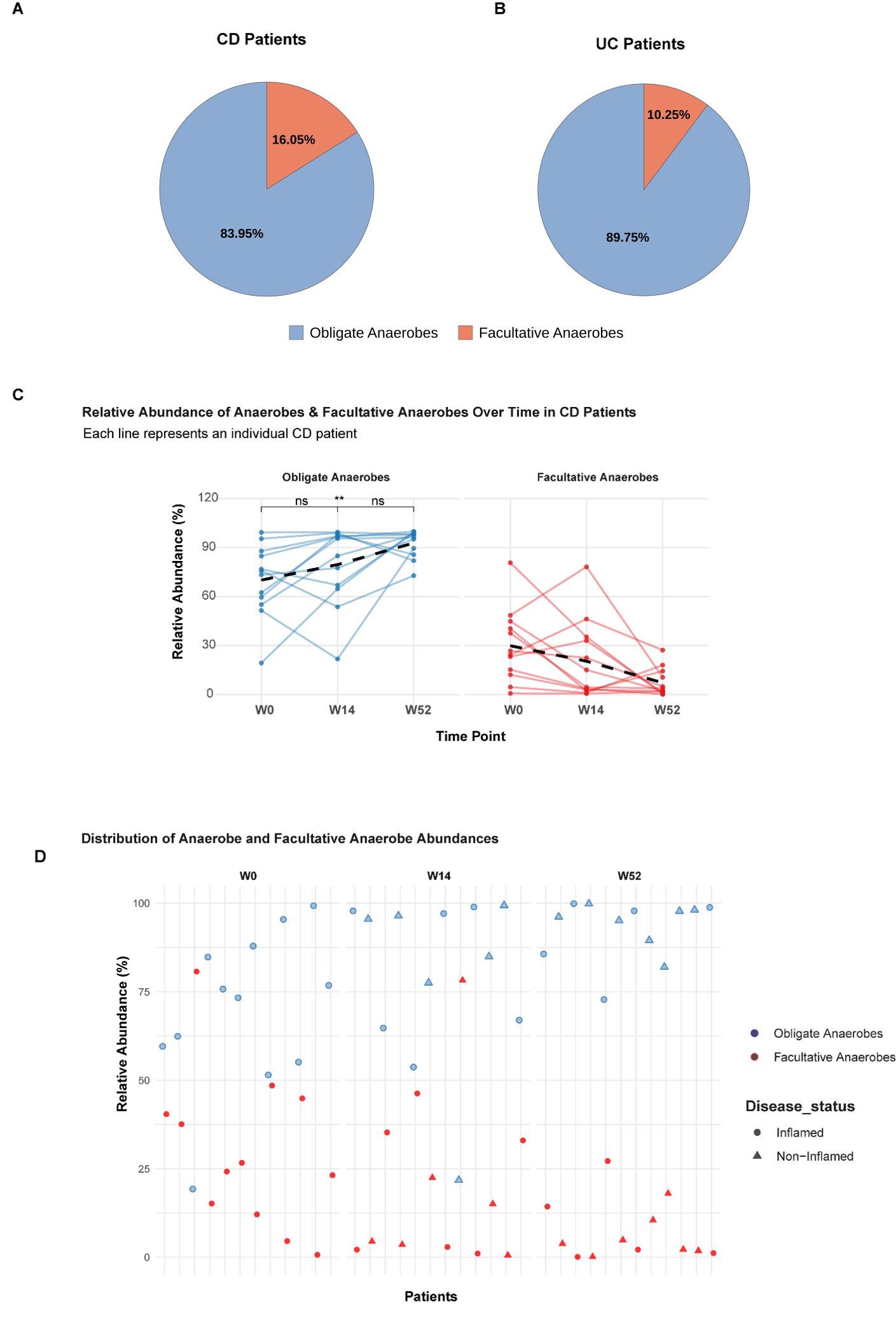

### Supplementary Figure 3

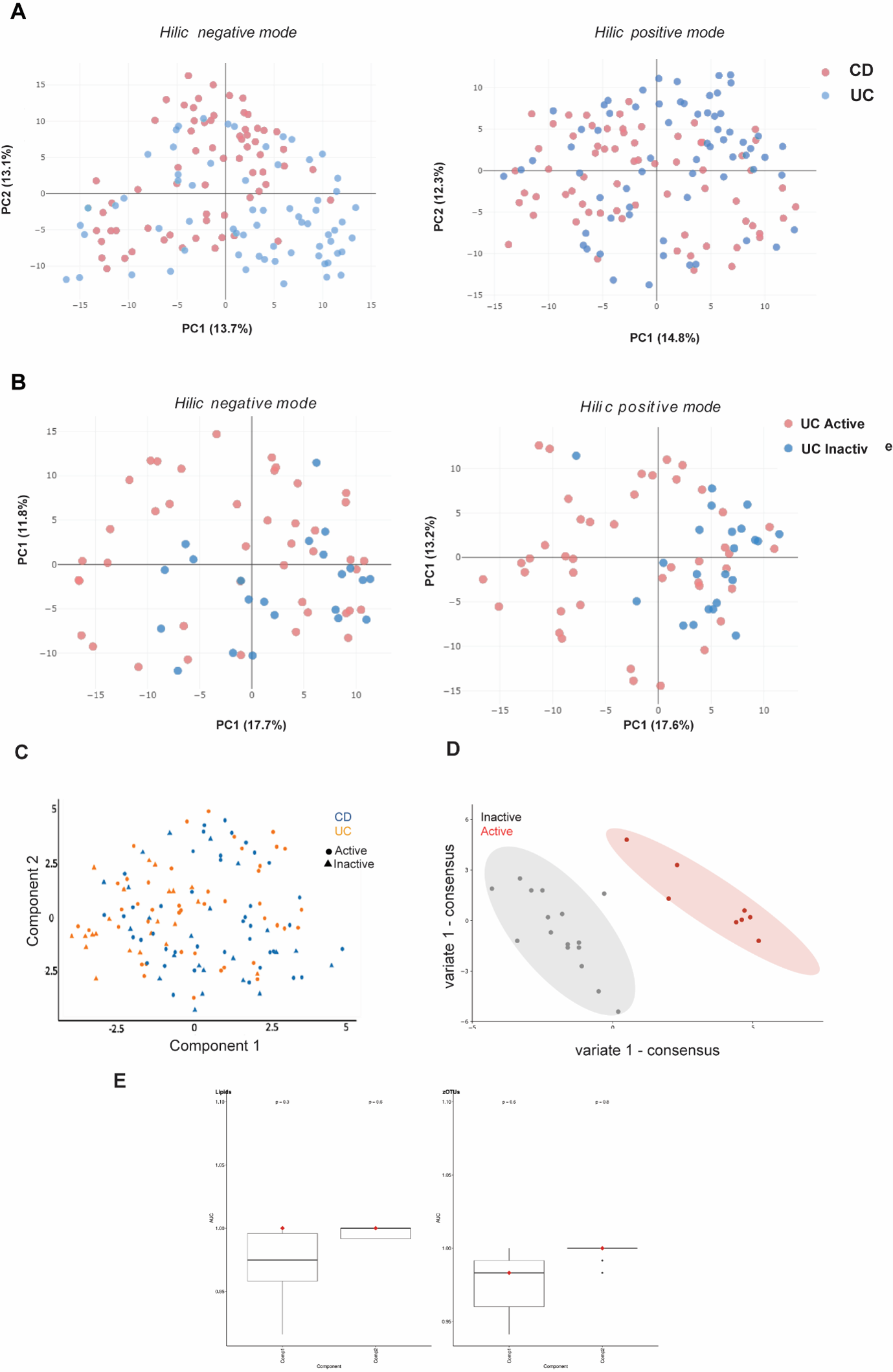
